# Performance of Machine Learning for Prehospital Stroke Recognition Depends on the Comparator: A Retrospective Cohort Study

**DOI:** 10.64898/2026.12.29.26371402

**Authors:** Yinyu Yao, Mehul D. Patel, Chudi Zhong, Ali Parlakturk

**Affiliations:** Kenan-Flagler Business School, University of North Carolina at Chapel Hill, Chapel Hill, NC, USA; Department of Emergency Medicine, University of North Carolina at Chapel Hill, Chapel Hill, NC, USA; Department of Emergency Medicine, Duke University, Durham, NC, USA; School of Data and Information Sciences, University of North Carolina at Chapel Hill, Chapel Hill, NC, USA; Department of Statistics and Operations Research, University of North Carolina at Chapel Hill, Chapel Hill, NC, USA

**Keywords:** emergency medical services, stroke recognition, clinical impression, machine learning, second-look decision support

## Abstract

**Background:** Prehospital stroke models are often compared with emergency medical services (EMS) stroke screens. We compared a machine learning model with screening and clinicians’ recorded impressions and evaluated model-assisted review of positive screens without a stroke impression.

**Methods:** We studied 20,313 adult encounters with documented stroke-screen results across ten North Carolina EMS systems in 2021–2023. Stroke required a first-listed ICD-10 code of I60–I63. We developed an XGBoost model using structured EMS data that excluded clinicians’ impression and symptom fields. An augmented model added the recorded stroke impression. We compared both models with screening, impression, and their combinations at matched specificity in cross-validation and temporal validation.

**Results:** Stroke was diagnosed in 3,527 encounters (17.4%). Clinicians recorded a stroke or transient ischemic attack impression for 423 of 741 strokes missed by screening. In cross-validation, the structured model’s sensitivity exceeded screening by 5.92 percentage points (95% CI, 4.76–7.11) and differed from impression by 0.30 points (95% CI, -0.68 to 1.41). The augmented model gained 1.24 points (95% CI, 0.60–1.89) over impression alone, with uncertain gains in temporal validation. Among screen-positive strokes, prenotification was recorded for 14.7% without a stroke impression versus 73.6% with one. Among positive screens without a stroke impression, the structured model flagged 82 of 95 strokes and 382 of 765 nonstrokes.

**Conclusions:** The structured model outperformed screening and performed similarly to clinical impression. Comparisons with screening alone can overstate added value. Model-assisted review of positive screens without a stroke impression warrants prospective evaluation.

**Clinical Perspective:** *What Is New?:*

- At matched specificity, a machine learning model using structured EMS data was more sensitive than stroke screening and performed similarly to clinicians’ recorded impressions.
- Clinicians documented concern for stroke or transient ischemic attack in 57% of strokes missed by screening.
- When the screen was positive but the clinician recorded no stroke impression, only 14 of 95 encounters with stroke had documented prenotification.

*What Are the Clinical Implications?:*

- Comparing a model with both screening and clinical impression helps distinguish improvement over a screening tool from improvement over clinicians’ documented assessments.
- A model could prompt reassessment when a screen is positive but the clinician has recorded no stroke impression.
- Prospective studies should determine whether such prompts improve timely recognition and justify the additional workload.

## Introduction

Early recognition of stroke by emergency medical services (EMS) clinicians can expedite assessment and access to treatment.[1] Formal stroke screens standardize the assessment of selected signs but capture only part of the clinician’s evaluation.[2] In a national analysis of ESO data, 11,077 of 34,504 encounters with an emergency department (ED) diagnosis of ischemic stroke (32.1%) lacked both a recorded EMS stroke impression and documented use of a stroke protocol.[3] A recorded stroke impression reflects a clinician’s suspicion or working diagnosis and may incorporate information beyond the screen. For example, a clinician may suspect stroke despite a negative screen because face, arm, and speech assessments can miss posterior circulation presentations.[4]

Many studies of prehospital stroke prediction have compared models with stroke scales.[5–7] A meta-analysis of eight retrospective studies of large vessel occlusion, most conducted in hospitals, reported a higher summary area under the receiver operating characteristic curve for machine learning models than for prehospital scales (0.87 versus 0.80).[8] Other studies used structured EMS data with limited information on impression or incorporated impression into models adapted from ED triage.[9, 10] To our knowledge, these studies did not evaluate how much a model adds beyond the clinician’s recorded impression when both flag the same proportion of patients without stroke.

A second opportunity arises when a screen is positive but the clinician records no stroke impression. Accepting every such screen would flag additional patients with and without stroke. A model might help clinicians decide which encounters warrant reassessment.

Among adults with a stroke-screen result documented by EMS, we asked how the choice of comparator affects the apparent benefit of a model using structured EMS data and whether adding stroke impression improves detection. We then examined recorded hospital prenotification and the trade-off between stroke detection and nonstroke flags when model-assisted review targets positive screens without a stroke impression.

## Methods

### Ethics approval and consent

The University of North Carolina at Chapel Hill Institutional Review Board approved this minimal-risk study of existing data by expedited review (Study 22-0866) and waived informed consent and HIPAA authorization. The study followed institutional guidelines.

### Data and code availability

The North Carolina Office of Emergency Medical Services (NC OEMS) provided the data through ESO under a data use agreement that precludes sharing by the authors. Requests for data access should be directed to the data custodians. Analysis code is available from the corresponding author on reasonable request.

Dr Parlakturk had full access to all the data in the study and takes responsibility for their integrity and the data analysis.

#### Study Design and Population

We conducted a retrospective cohort study using electronic patient-care reports (ePCRs) from ten North Carolina EMS systems that used ESO software (ESO Solutions, Austin, TX). Reports followed the National EMS Information System (NEMSIS) version 3.4 standard.[11] Participating hospitals returned ED and inpatient diagnoses through ESO’s Health Data Exchange. Based on linkage completeness, six systems contributed encounters from January 2021 through June 2023 and four from January through June 2023 (Table S1).

The source extract included encounters with stroke screening, a cerebrovascular impression, or use of a stroke/transient ischemic attack (TIA) protocol. We included emergency responses (9-1-1 calls, including qualifying mutual-aid and intercept responses) for patients aged 18 years or older whose sex was recorded as male or female. We required a documented positive, negative, or nonconclusive stroke-screen result. A scale name alone was insufficient. We excluded encounters without a usable diagnosis and those with stroke codes only in nonprimary positions (Figure 1, Additional Methods 1).

**Figure 1.**
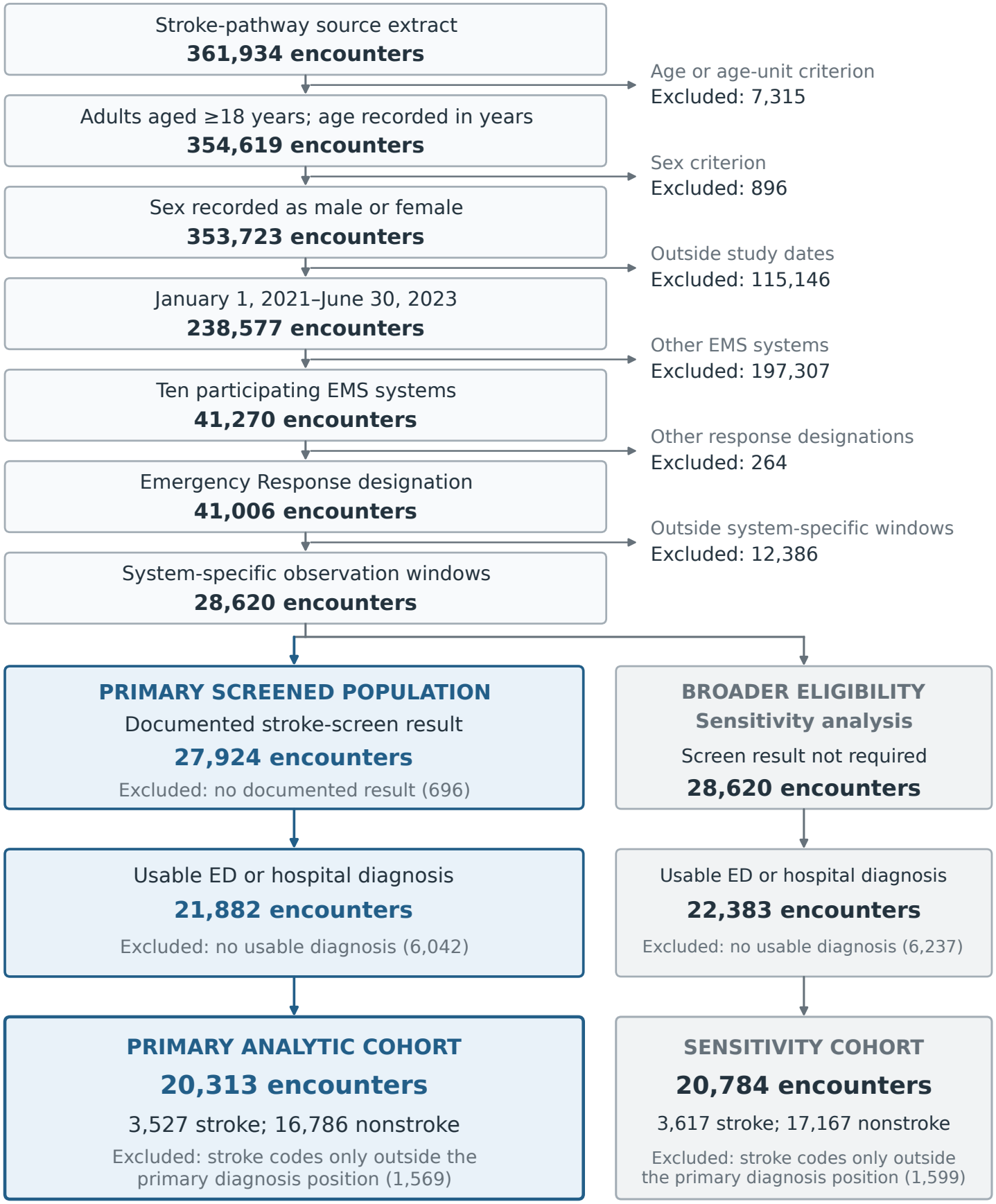
Selection of the primary and broader cohorts. The source extract included encounters identified through screening, cerebrovascular impression, or stroke/TIA protocol use. Only the primary cohort required a documented screen result. Exclusions are sequential. Both cohorts required a usable diagnosis and excluded encounters with I60–I63 codes only in nonprimary positions. ED indicates emergency department and TIA, transient ischemic attack.

#### Outcome and Field Comparators

Stroke required a first-listed International Classification of Diseases, Tenth Revision (ICD-10) code of I60–I63 in either the ED or hospital record.[12] We mapped primary-diagnosis text to codes only when neither source supplied usable codes (Table S2). Encounters with a usable diagnosis and no I60–I63 code were classified as nonstroke. A first-listed diagnosis may differ from a formally assigned principal diagnosis. Codes can reflect sequelae or recrudescence,[13, 14] and hospital records may identify strokes missed in the ED.[15]

Screening was positive if any recognized stroke scale was positive. We defined a stroke impression as a primary or secondary EMS impression explicitly indicating cerebral infarction, qualifying nontraumatic intracranial hemorrhage, or TIA. TIA indicated cerebrovascular concern but did not meet the primary stroke outcome.[16, 17] We compared each model with the screen, the clinician’s recorded impression, both positive (screen AND impression), and either positive (screen OR impression). Table S3 and Additional Methods 2–3 describe screening and the 18 qualifying impression entries.

#### Model Development and Validation

We fitted two models using XGBoost, a gradient-boosted tree method. The structured model used 86 predictors spanning demographics (including recorded race), examination findings, medical history, complaints, physiology, and screening. It excluded clinicians’ impression and symptom fields, stroke protocol use, diagnoses, destination, prenotification, transport priority, and scene and transport intervals. The augmented model added only the recorded stroke impression (Table S4).

We evaluated held-out encounters using fivefold stratified cross-validation. Within training subsets, we imputed numeric and categorical values with medians and modes, respectively, and fitted the encoding procedures. For temporal validation, we trained on encounters before July 1, 2022, and tested on those from that date through June 30, 2023. We also evaluated the structured model by holding out each EMS agency in turn.[18] Model settings were fixed (Additional Methods 4).

#### Statistical Analysis: Comparisons at Matched Specificity

Sensitivity and specificity were the proportions of stroke and nonstroke encounters, respectively, classified correctly. To compare each model with a field rule, we set the model’s threshold so that it flagged the same proportion of nonstroke encounters as the rule (matched specificity) and compared the proportion of strokes each detected. We also compared the two models directly at each rule’s specificity.

We calculated percentile 95% confidence intervals (CIs) using 2,000 paired bootstrap samples, resampling encounters within outer folds in cross-validation and across the fixed temporal test set in temporal validation. We re-estimated each rule’s specificity in each sample and kept fitted scores fixed (Additional Methods 5).

#### Second Look at Positive Screens Without a Stroke Impression

A discordant screen was a positive screen without a recorded stroke impression. Typical presentations included a chief or secondary complaint of stroke or TIA, facial droop, speech disturbance, or focal weakness or numbness. All others were classified as nonspecific.

Among screen-positive encounters, we compared recorded stroke prenotification by impression status using separate linear probability models for strokes and nonstrokes with agency fixed effects and robust standard errors. We repeated the comparisons using timing-confirmed alerts and, separately, adjustment for agency–hospital pairs (Additional Methods 6).

We retained every stroke impression as a positive flag. We then compared accepting all discordant screens with accepting only those flagged by each model. A separate rule selected discordant screens with one of four other impression labels. We counted additional strokes and nonstroke flags relative to impression alone.

For these decisions, we used threefold cross-validation within each training set to maximize sensitivity subject to a 30% false-positive rate (FPR) cap. The 30% cap was fixed before evaluation and is close to the false-positive rate of screening (30.04%). We applied the thresholds unchanged to held-out encounters without recalibrating them for discordant screens. These decisions were separate from the matched-specificity comparisons. In a separate analysis, we retained all screen OR impression positives and reviewed encounters flagged by neither signal (Additional Methods 5–6).

#### Secondary Analyses

We assessed diagnosis availability before outcome exclusions and examined model–impression disagreement, within-agency performance, demographic subgroups, and calibration before and after correction for class weighting.[19] Sensitivity analyses varied screen and outcome definitions, predictors, model family, and eligibility (Additional Methods 1–2 and 4–8). We used Python 3.12, with assistance from Codex (OpenAI) in developing analysis scripts. TRIPOD+AI, RECORD, and PROBAST+AI informed reporting and appraisal.[20–22]

## Results

### Study Cohort

Of 28,620 emergency responses meeting demographic, agency, and observation-window criteria, 27,924 had a documented stroke-screen result. Of these, 21,882 (78.4%) had a usable ED or hospital diagnosis code, including codes mapped from diagnosis text. Excluding 1,569 encounters with I60–I63 codes only in nonprimary positions left 20,313 encounters, including 3,527 strokes (17.4%, Figure 1). Of these strokes, 2,916 (82.7%) were ischemic and 611 (17.3%) were hemorrhagic. Median age was 71 years (interquartile range, 58–81), and 11,531 encounters (56.8%) had female sex recorded (Table 1). Among 25,352 screened encounters with a standardized hospital destination, diagnosis availability showed little association with a positive screen or stroke impression after stratification by hospital, year, and agency (Table S5).

**Table 1.**
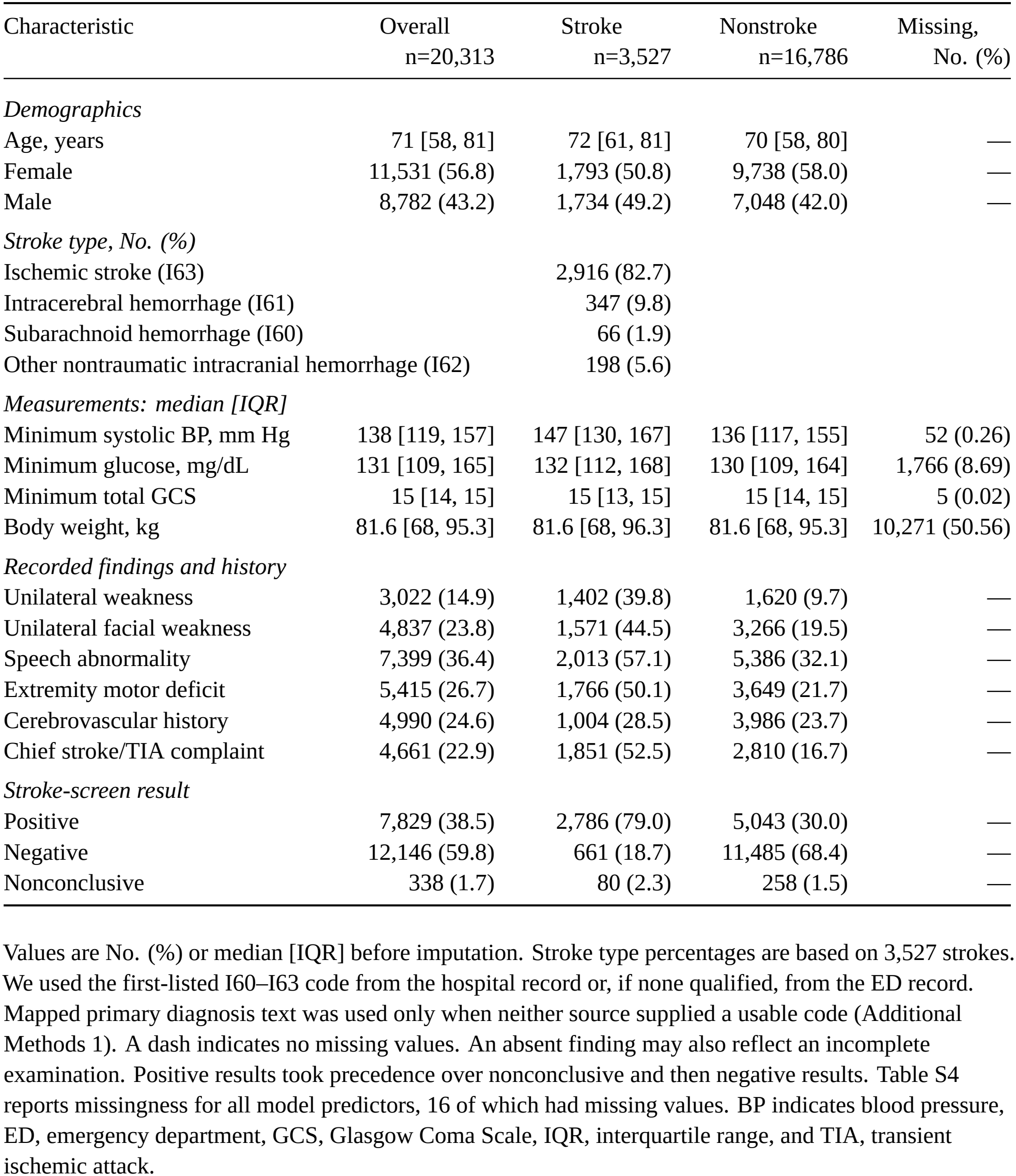
Clinical characteristics of adults with a documented stroke-screen result. Values are No. (%) or median [IQR] before imputation. Stroke type percentages are based on 3,527 strokes. We used the first-listed I60–I63 code from the hospital record or, if none qualified, from the ED record. Mapped primary diagnosis text was used only when neither source supplied a usable code (Additional Methods 1). A dash indicates no missing values. An absent finding may also reflect an incomplete examination. Positive results took precedence over nonconclusive and then negative results. Table S4 reports missingness for all model predictors, 16 of which had missing values. BP indicates blood pressure, ED, emergency department, GCS, Glasgow Coma Scale, IQR, interquartile range, and TIA, transient ischemic attack.

| Characteristic | Overall | Stroke | Nonstroke | Missing, |
|  | n=20,313 | n=3,527 | n=16,786 | No. (%) |
|---|---|---|---|---|
| *Demographics* |  |  |  |  |
| Age, years | 71 [58, 81] | 72 [61, 81] | 70 [58, 80] | — |
| Female | 11,531 (56.8) | 1,793 (50.8) | 9,738 (58.0) | — |
| Male | 8,782 (43.2) | 1,734 (49.2) | 7,048 (42.0) | — |
| *Stroke type, No. (%)* |  |  |  |  |
| Ischemic stroke (I63) |  | 2,916 (82.7) |  |  |
| Intracerebral hemorrhage (I61) |  | 347 (9.8) |  |  |
| Subarachnoid hemorrhage (I60) |  | 66 (1.9) |  |  |
| Other nontraumatic intracranial hemorrhage (I62) |  | 198 (5.6) |  |  |
| *Measurements: median [IQR]* |  |  |  |  |
| Minimum systolic BP, mm Hg | 138 [119, 157] | 147 [130, 167] | 136 [117, 155] | 52 (0.26) |
| Minimum glucose, mg/dL | 131 [109, 165] | 132 [112, 168] | 130 [109, 164] | 1,766 (8.69) |
| Minimum total GCS | 15 [14, 15] | 15 [13, 15] | 15 [14, 15] | 5 (0.02) |
| Body weight, kg | 81.6 [68, 95.3] | 81.6 [68, 96.3] | 81.6 [68, 95.3] | 10,271 (50.56) |
| *Recorded findings and history* |  |  |  |  |
| Unilateral weakness | 3,022 (14.9) | 1,402 (39.8) | 1,620 (9.7) | — |
| Unilateral facial weakness | 4,837 (23.8) | 1,571 (44.5) | 3,266 (19.5) | — |
| Speech abnormality | 7,399 (36.4) | 2,013 (57.1) | 5,386 (32.1) | — |
| Extremity motor deficit | 5,415 (26.7) | 1,766 (50.1) | 3,649 (21.7) | — |
| Cerebrovascular history | 4,990 (24.6) | 1,004 (28.5) | 3,986 (23.7) | — |
| Chief stroke/TIA complaint | 4,661 (22.9) | 1,851 (52.5) | 2,810 (16.7) | — |
| *Stroke-screen result* |  |  |  |  |
| Positive | 7,829 (38.5) | 2,786 (79.0) | 5,043 (30.0) | — |
| Negative | 12,146 (59.8) | 661 (18.7) | 11,485 (68.4) | — |
| Nonconclusive | 338 (1.7) | 80 (2.3) | 258 (1.5) | — |

### How Much Did the Model Add Beyond Screening and Clinical Impression?

Screening identified 2,786 strokes and clinical impression identified 3,114. Of the 741 strokes missed by screening, 423 (57.1%) had a recorded stroke impression. Conversely, 95 strokes had a positive screen without a stroke impression. Together, the two signals identified 3,209 strokes, leaving 318 flagged by neither (Table S6).

In cross-validation, the structured model’s sensitivity was 84.91% versus 78.99% for screening at 69.96% specificity, a difference of 5.92 percentage points (95% CI, 4.76–7.11), or approximately 209 net additional stroke detections. At the specificity of clinical impression (64.44%), sensitivity was 88.59% for the model and 88.29% for impression, a difference of 0.30 points (95% CI, -0.68 to 1.41). The model gained 4.26 points (95% CI, 2.96–5.44) over screen AND impression at 74.51% specificity and differed by -0.28 points (95% CI, -1.16 to 0.59) from screen OR impression at 59.88% specificity (Table 2, Figure 2).

**Figure 2.**
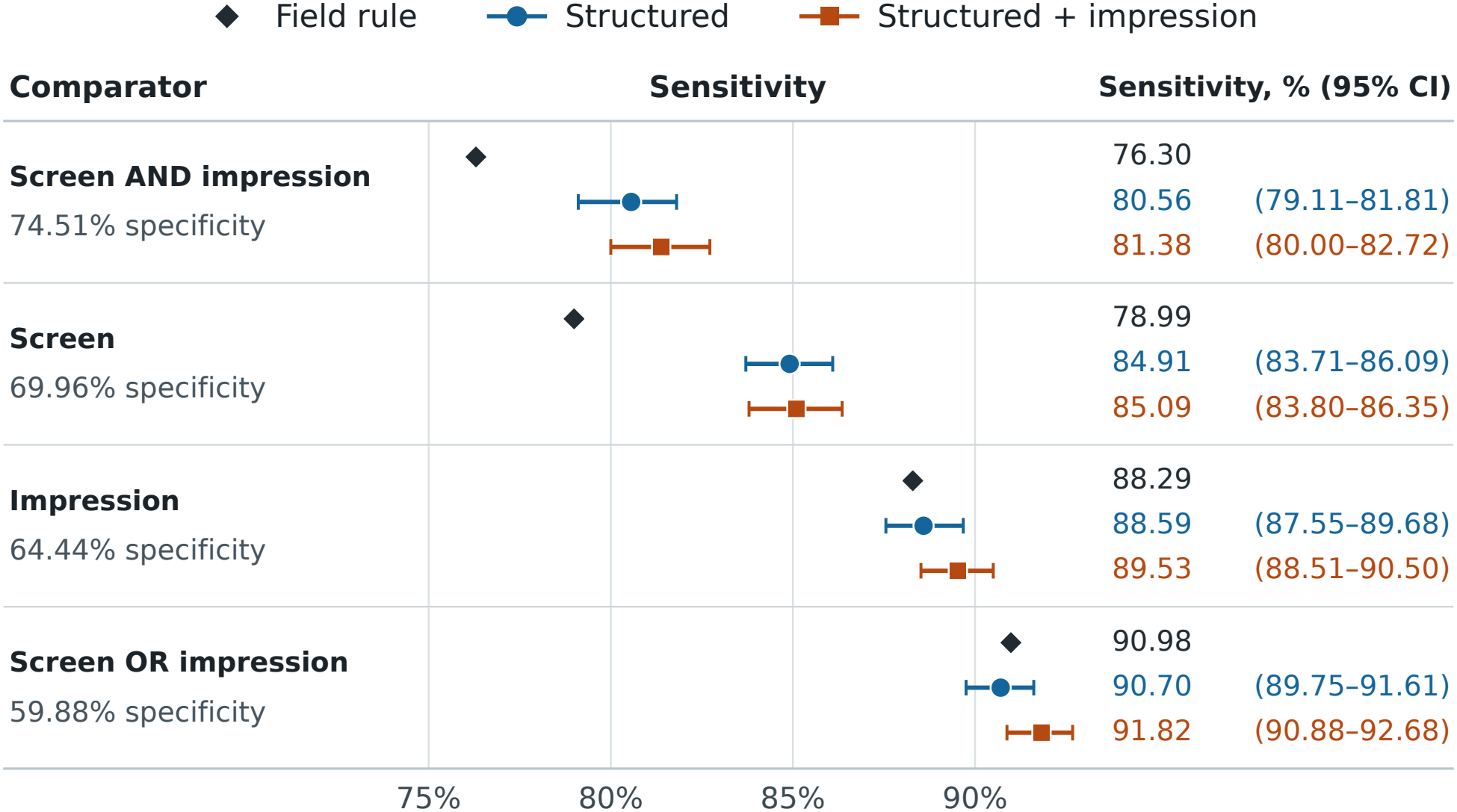
Sensitivity at matched specificity in fivefold cross-validation. Each diamond shows the sensitivity of a field rule. Circles and squares show sensitivity of the structured and augmented models at that rule’s specificity. Horizontal bars show 95% paired bootstrap CIs for model sensitivity. Table 2 reports paired sensitivity differences.

**Table 2.** Model sensitivity at specificity matched to documented field rules. Differences are model sensitivity minus field-rule sensitivity. Model sensitivity was interpolated separately at each rule’s specificity. Each of 2,000 paired bootstrap samples within outer folds re-estimated comparator specificity with predictions held fixed. A 1-percentage-point difference corresponds to approximately 35 strokes. No equivalence margin was specified. Table S7 includes direct comparisons between models.

| Predictor set | Model sensitivity, % | Sensitivity difference, percentage points (95% CI) |
|---|---|---|
| *Screen AND impression: specificity 74.51%; sensitivity 76.30%* |  |  |
| Structured | 80.56 | 4.26 (2.96–5.44) |
| Structured + impression | 81.38 | 5.09 (3.74–6.38) |
| *Screen: specificity 69.96%; sensitivity 78.99%* |  |  |
| Structured | 84.91 | 5.92 (4.76–7.11) |
| Structured + impression | 85.09 | 6.10 (4.78–7.45) |
| *Impression: specificity 64.44%; sensitivity 88.29%* |  |  |
| Structured | 88.59 | 0.30 (−0.68 to 1.41) |
| Structured + impression | 89.53 | 1.24 (0.60–1.89) |
| *Screen OR impression: specificity 59.88%; sensitivity 90.98%* |  |  |
| Structured | 90.70 | −0.28 (−1.16 to 0.59) |
| Structured + impression | 91.82 | 0.84 (0.23–1.39) |

At matched specificity, the augmented model’s sensitivity exceeded that of impression alone by 1.24 points (95% CI, 0.60–1.89) and that of screen OR impression by 0.84 points (95% CI, 0.23– 1.39). At those specificities, adding impression to the structured model increased sensitivity by 0.94 points (95% CI, 0.08–1.71) and 1.12 points (95% CI, 0.39–1.81), respectively (Table S7).

In the temporal test of 10,335 encounters (1,712 strokes), the structured model again outperformed screening (3.46 points, 95% CI, 1.57–5.32) and performed similarly to impression (-0.91 points, 95% CI, -2.44 to 0.76). The augmented model outperformed the structured model at the specificities of impression and screen OR impression, but gains over the corresponding field rules were uncertain (0.94 points, 95% CI, -0.18 to 2.10, and 0.76 points, 95% CI, -0.17 to 1.68, respectively, Table S8).

At a threshold matching overall impression specificity, positive screens were more common among the 164 strokes identified only by the structured model, whereas age 18–54 years and cerebrovascular history were more common among the 154 identified only by impression (Table S9). Among the 413 strokes without a stroke impression, the model identified fewer of those with a dizziness complaint (12 of 52, 23.1%) or a headache complaint (17 of 60, 28.3%) than of those without (152 of 361, 42.1%, and 147 of 353, 41.6%, Table S9).

Unadjusted impression specificity ranged from 34.1% to 73.6% across the ten agencies. Within-agency CIs for the difference in sensitivity included zero in nine agencies and favored impression in Agency F (Table S10). Compared with impression, the model was less sensitive at ages 18–54 and more sensitive at ages 75–84, while CIs for sensitivity differences included zero in both sex groups and all four race and ethnicity groups with estimable intervals (Table S11).

Without complaint predictors, the structured model still exceeded screening by 4.13 points but fell 1.17 points below impression (Tables S7 and S12). With the same 86 predictors, logistic regression had the same AUROC as XGBoost (0.849), and four other model families ranged from 0.840 to 0.849 (Table S12). The findings were similar when we changed screening, coding, or eligibility criteria or excluded race (Tables S7 and S13). When the outcome included TIA, the structured model was less sensitive than impression (-2.09 points, 95% CI, -3.21 to -1.03). This was expected, because the impression definition includes TIA and the model was trained on stroke alone.

### What Did a Second Look at Discordant Screens Identify?

Among 7,829 encounters with a positive screen, 860 lacked a stroke impression (95 strokes and 765 nonstrokes). Among screen-positive strokes, discordance was more frequent with nonspecific than typical complaints (13.2% versus 1.6%, Table S14). EMS clinicians documented prenotification for 14 of 95 screen-positive strokes without a stroke impression (14.7%) and 1,981 of 2,691 with one (73.6%). After adjustment for agency, recorded prenotification was 62.4 percentage points more frequent with a stroke impression (95% CI, 54.3–70.5). Among nonstrokes, the rates were 9.8% without a stroke impression and 69.2% with one. The gap persisted for timing-confirmed alerts and within agency–hospital pairs (Table S15).

Accepting every discordant screen added 95 strokes and 765 nonstroke flags beyond impression alone. At training-selected thresholds, the structured model flagged 82 of these strokes (86.3%, 95% CI, 79.7–92.9) and 382 nonstrokes (49.9%, 95% CI, 46.3–53.5). Compared with accepting all discordant screens, this left 13 strokes unflagged and avoided 383 nonstroke flags. The augmented model flagged 35 strokes and 92 nonstrokes, and the four-label rule flagged 75 strokes and 483 nonstrokes (Table 3).

**Table 3.** Second look at positive screens without a recorded stroke impression. All strategies retain every positive stroke impression. Counts and percentages in the first two numeric columns refer only to additional flags among discordant encounters. The last two columns give sensitivity and specificity across all 20,313 encounters in cross-validation or the 10,335 encounters in the temporal test subset. Accepting every discordant screen is equivalent to screen OR impression. Models used thresholds selected during training without subgroup recalibration. The four-label rule flags alternative impressions of altered mental status, weakness, generalized muscle weakness, or dizziness and giddiness. Additional Methods 6 gives the exact labels. Table S16 reports 95% CIs and paired comparisons.

| Review strategy | Strokes flagged, No. (%) | Nonstrokes flagged, No. (%) | Overall sensitivity, % | Overall specificity, % |
|---|---|---|---|---|
| *Cross-validation (95 discordant strokes and 765 discordant nonstrokes)* |  |  |  |  |
| Impression alone | 0 (0) | 0 (0) | 88.29 | 64.44 |
| Accept all | 95 (100) | 765 (100) | 90.98 | 59.88 |
| Structured model | 82 (86.3) | 382 (49.9) | 90.62 | 62.16 |
| Structured + impression | 35 (36.8) | 92 (12.0) | 89.28 | 63.89 |
| Four-label rule | 75 (78.9) | 483 (63.1) | 90.42 | 61.56 |
| *Temporal validation (49 discordant strokes and 417 discordant nonstrokes)* |  |  |  |  |
| Impression alone | 0 (0) | 0 (0) | 88.49 | 65.43 |
| Accept all | 49 (100) | 417 (100) | 91.36 | 60.59 |
| Structured model | 40 (81.6) | 207 (49.6) | 90.83 | 63.03 |
| Structured + impression | 21 (42.9) | 51 (12.2) | 89.72 | 64.84 |
| Four-label rule | 37 (75.5) | 264 (63.3) | 90.65 | 62.37 |

In temporal testing, the structured model flagged 40 of 49 discordant strokes (81.6%) and 207 of 417 nonstrokes (49.6%, Table S16).

In cross-validation, discordant screens accounted for 82 of the 119 strokes the structured model identified beyond impression (68.9%, 95% CI, 60.2–76.7, Table S16). In a separate analysis of encounters flagged by neither screening nor impression, the structured model flagged 37 of 318 strokes and 293 nonstrokes (Table S17).

### Discrimination and Calibration

Across all encounters, the structured model’s AUROC was 0.849 (95% CI, 0.843–0.856) in cross-validation, 0.849 (95% CI, 0.839–0.859) in temporal validation, and 0.830 with each agency held out in turn (Table 4). Correcting for class weighting lowered the cross-validated Brier score from 0.155 to 0.106 without changing classifications (Table S18, Figure S1).

**Table 4.** Model discrimination and classification performance across validation designs. AUROC indicates area under the receiver operating characteristic curve, AUPRC, area under the precision–recall curve (average precision), and FPR, false-positive rate. Intervals use 1,000 paired samples in cross-validation and 2,000 in the structured-model temporal test. Values without intervals are point estimates. Sensitivity and specificity use training-selected thresholds under a 30% development FPR cap. These values describe each model on its own, before applying the review strategies in Table 3. Each held-out agency had at least 40 strokes and 40 nonstrokes.

| Predictor set | Test sample | AUROC (95% CI) | AUPRC (95% CI) | Specificity (%) | Sensitivity (%) |
|---|---|---|---|---|---|
| *Cross-validation* |  |  |  |  |  |
| Structured | 20,313 | 0.849 (0.843–0.856) | 0.549 (0.531–0.567) | 69.67 | 85.09 |
| Structured + impression | 20,313 | 0.853 (0.847–0.860) | 0.551 (0.532–0.569) | 69.41 | 85.80 |
| *Temporal test* |  |  |  |  |  |
| Structured | 10,335 | 0.849 (0.839–0.859) | 0.545 (0.520–0.571) | 70.58 | 83.47 |
| Structured + impression | 10,335 | 0.854 | 0.548 | 70.52 | 85.28 |
| *Agency-held-out evaluation* |  |  |  |  |  |
| Structured | 20,313 | 0.830 | 0.520 | 71.67 | 80.41 |

## Discussion

Among adults with stroke-screen results documented by EMS, a machine learning model using structured EMS data was more sensitive than the screen and performed similarly to the clinician’s recorded impression at matched specificity. Positive screens without a stroke impression identified a small group with infrequent documented prenotification. A second look using the structured model identified most strokes in this group while flagging about half of its nonstrokes.

### Why the Comparator Matters

Clinicians had already recorded a stroke impression in more than half of the strokes missed by screening. A model that detects such cases can improve on the screen without adding to the clinician’s assessment. The difference between the model and screening was nearly 6 percentage points, yet the difference from impression was less than half a point when each comparison held nonstroke flagging constant. The upper confidence limit of the model’s gain over impression was 1.4 points, and the lower limit of its gain over screening was 4.8 points. In temporal validation the corresponding limits were 0.8 and 1.6 points. Many studies, including those in a recent meta-analysis of large vessel occlusion models,[8] compared models with scales. Reporting performance against both comparators helps distinguish what a model adds to a formal screen from what it adds to documented clinical judgment.

Similar overall sensitivity concealed differences in which strokes the model and clinicians identified. Among strokes without a stroke impression, the model less often identified those with dizziness or headache, so it may share some of the blind spots of screening. Impression specificity also varied widely across agencies, so what a model adds beyond impression may differ by setting. Adding impression to structured data modestly improved cross-validated sensitivity over both impression alone and the rule accepting either positive signal. The corresponding temporal estimates were less precise. These findings support evaluating ways to combine structured data and clinical judgment without assuming that the same model is best for every task.

### Why Reassess Discordant Screens?

A rule that accepts every positive screen counts all 95 discordant strokes as detected. Yet only 14 had documented prenotification. Because prenotification has been associated with faster in-hospital evaluation and treatment,[23] this discrepancy warrants prospective study. One question is whether a prompt to reconsider the screen before arrival changes communication with the receiving hospital.

Targeting discordant screens captured more than two thirds of the additional strokes the structured model identified beyond clinical impression. The augmented model flagged fewer nonstrokes but also identified fewer strokes in this group. Its advantage in the full cohort did not carry over to this specific review task at the training-selected thresholds. The choice of threshold should reflect both the consequences of missing a stroke and the workload of reassessment. Unlike a screen or a recorded impression, a model’s threshold can be adjusted to the workload a system will accept. At illustrative thresholds, review of encounters flagged by neither signal ranged from 15 additional strokes with 107 nonstroke flags to 208 additional strokes with 3,295 nonstroke flags (Table S17).

### Strengths and Limitations

We compared all four field rules in the same cohort and assessed performance over time and across EMS systems.

The cohort represents screened adults with linked diagnoses. Generalizability to all adult 9-1-1 responses is uncertain. Screening decisions and incomplete diagnosis linkage could have influenced selection. We did not adjudicate first-listed diagnoses for acute stroke. Some encounters with stroke codes only in nonprimary positions may have represented acute events. Agreement between mapped text and native coding does not establish clinical accuracy. Recorded complaints cannot establish stroke location.

Completed ePCRs cannot establish which predictors clinicians had at the decision point. The same applies to the impression, which may be entered after hand-off with knowledge of the hospital’s initial assessment. This would favor impression in our comparisons. Screening preceded prenotification in 3,864 of 4,246 encounters with both times (91.0%), but timing data were incomplete (Table S15). An absent impression does not rule out clinical concern, and an absent alert record does not rule out a radio or telephone call. Documentation practices may differ across agencies, hospitals, and impression groups. The observed prenotification gap therefore cannot quantify the gap in actual communication.

Analyses of discordant screens were post hoc. Bootstrap intervals were conditional on fitted scores and did not account for shared training sets or repeated encounters by the same patient, as patient identifiers were unavailable. Secondary comparisons were exploratory. We adjusted for multiple testing only for the nine features compared between model-only and impression-only detections. Four systems contributed only in 2023, so temporal differences may also reflect agency composition. Confidence intervals that include zero do not establish equivalence.

The 30% development cap was not a validated workload limit. Additional flags may reflect concerns already recognized by clinicians. For example, three of the 37 additional strokes flagged beyond screening and impression had a recorded stroke/TIA protocol. We did not measure changes in treatment, workload, functional outcomes, or downstream harms.

### Conclusion

A model built from structured EMS data outperformed stroke screening and performed similarly to clinicians’ recorded impressions at matched specificity. Comparisons with screening alone can therefore overstate the model’s added value. Positive screens without a stroke impression are a promising target for a second look. Prospective evaluation should establish whether reassessment using information available at the decision point improves care at an acceptable workload.

## Supporting information

TRIPOD+AI checklist

## Acknowledgments

The NC OEMS and the NC EMS Data System supports state, regional and local EMS and healthcare related service delivery from a patient care, resource allocation, and regulatory perspective. This manuscript has been reviewed by NC EMS Data System investigators for scientific content and consistency of data interpretation with previous NC EMS Data System publications prior to submission for publication.

The authors used Claude (Anthropic) and ChatGPT (OpenAI) to assist with editing the manuscript text and checking selected analyses, and Codex (OpenAI) to assist with developing Python data-analysis scripts. The authors reviewed all content and take full responsibility for it.

## Supplemental Material

Additional Methods 1–8, Tables S1–S18, Figure S1, and Reference 24.

## Non-standard Abbreviations and Acronyms

AUPRC: Area under the precision–recall curve
AUROC: Area under the receiver operating characteristic curve
ePCR: Electronic patient-care report
EMS: Emergency medical services
FPR: False-positive rate
GCS: Glasgow Coma Scale
ICD-10: International Classification of Diseases, Tenth Revision
NC OEMS: North Carolina Office of Emergency Medical Services
NEMSIS: National EMS Information System
PROBAST+AI: Prediction model Risk Of Bias ASsessment Tool + Artificial Intelligence
RECORD: REporting of studies Conducted using Observational Routinely-collected health Data
TIA: Transient ischemic attack
TRIPOD+AI: Transparent Reporting of a multivariable prediction model for Individual Prognosis Or Diagnosis + Artificial Intelligence
XGBoost: Extreme Gradient Boosting

