## Supplemental Material for "Performance of Machine Learning for Prehospital Stroke Recognition Depends on the Comparator: A Retrospective Cohort Study"

Additional Methods 1–8, Tables S1–S18, and Figure S1 accompany the main manuscript. Citations follow its reference numbering. Page numbers link to the corresponding sections.

#### Contents



| Item | Contents | Page |
| --- | --- | --- |
| Methods 1 | Eligibility, diagnoses, and linkage | S2 |
| Methods 2 | Stroke-screen results and missing data | S3 |
| Methods 3 | Definition of a recorded stroke impression | S4 |
| Methods 4 | Predictors, model settings, and validation | S4 |
| Methods 5 | Specificity matching, uncertainty, and additional review | S5 |
| Methods 6 | Presentation, prenotification, and review of discordant screens | S6 |
| Methods 7 | Model–impression disagreement and subgroup analyses | S7 |
| Methods 8 | Class-weight correction and calibration | S7 |
| Table S1 | Observation windows and stroke prevalence by EMS system | S8 |
| Table S2 | Agreement between mapped diagnoses and source codes | S9 |
| Table S3 | Stroke-screen assessments and encounter categories | S10 |
| Table S4 | Model predictors and missing values before imputation | S11 |
| Table S5 | Availability of ED or hospital diagnoses | S13 |
| Table S6 | Overlap of screening, clinical impression, and model flags | S14 |
| Table S7 | Cross-validated sensitivity at matched specificity | S15 |
| Table S8 | Temporal validation at matched specificity | S16 |
| Table S9 | Strokes identified by only the model or only clinical impression | S17 |
| Table S10 | Agency-held-out validation and within-agency comparisons | S18 |
| Table S11 | Performance and motor findings by demographic group | S19 |
| Table S12 | Discrimination and sensitivity by model and predictor set | S20 |
| Table S13 | Sensitivity to outcome definition, predictor selection, and eligibility | S21 |
| Table S14 | Screen–impression discordance by clinical presentation | S23 |
| Table S15 | Recorded prenotification and timing of screening | S24 |
| Table S16 | Second look at positive screens without a stroke impression | S26 |
| Table S17 | Review of encounters flagged by neither screening nor impression | S28 |
| Table S18 | Probability estimates before and after class-weight correction | S29 |
| Figure S1 | Model calibration in two validation designs | S29 |



**Abbreviations.** AUPRC, area under the precision–recall curve. AUROC, area under the receiver operating characteristic curve. CI, confidence interval. CV, cross-validation. ED, emergency department. EMS, emergency medical services. FN, false negative. FP, false positive. FPR, false-positive rate. HC3, heteroskedasticity-consistent covariance estimator, type 3. IQR, interquartile range. pp, percentage points. TIA, transient ischemic attack. TN, true negative. TP, true positive.

### Additional Methods 1. Eligibility, diagnoses, and linkage

The source extract required documented stroke screening, primary/secondary stroke or related cerebrovascular impression, or stroke/TIA protocol use; its 361,934 records represent a selected EMS population. Sequential restrictions required adult age in years, recorded Male/Female sex, January 2021–June 2023 dates, ten-system membership, Emergency Response designation, system-specific windows, and a documented stroke-screen result (main Figure 1; Table S1). Eligibility fields were age and units (EPATIENT_15/16), sex (EPATIENT_13), date (ETIMES_03), system (ERESPONSE_02), and response type (ERESPONSE_05). Eligible response values began Emergency Response; dates were at or after each system’s start and before July 1, 2023. Result eligibility did not depend on positivity. A scale name without a result was insufficient unless another assessment supplied a result; predictor completeness was unrestricted. The broader sensitivity cohort allowed screening, impression, or protocol entry, with models fitted separately.

**Diagnosis sources.** Native ED/hospital codes retained source-assigned priorities: priority 1 denoted the primary (first-listed) position, not necessarily formal ICD-10-CM principal-diagnosis assignment. A third source supplied primary-diagnosis text without ICD-10 codes. Investigators assigned ICD-10-CM codes using predefined exact, synonym, substring/superstring, and code-family mappings based on published ICD-10-CM descriptions.[12] Mapped codes served as primary diagnoses only when neither coded source supplied a usable diagnosis; they never replaced coded diagnoses. Availability required a nonempty encounter-linked code beginning with a letter after trimming outer spaces. Codes were not independently checked against a complete ICD-10 list.

Primary-position I60–I63 in any eligible source defined a positive outcome. Available diagnoses without I60–I63 were negative; nonprimary-only stroke codes were excluded, not presumed historical or nonstroke. Missing diagnoses were not negative.

**Stroke type.** For main Table 1, we assigned stroke type from the first-listed hospital I60–I63 code for 2,497 of the 3,527 strokes (1,149 qualifying through the hospital record alone and 1,348 through both records). We used the first-listed ED code for 751 strokes and mapped diagnosis text for the remaining 279.

Among the 1,348 strokes with qualifying native codes in both records, the ED and hospital codes differed at the three-character level in 18 (1.3%). In 14 cases, the codes indicated different hemorrhagic subtypes (I60–I62). In the other four, the ED code was I63 and the hospital code was I61.

Outcomes depended solely on mapped free text in 1,504 encounters, including 279 strokes. In 18 of these 279 encounters, both ED and hospital text mapped to a stroke code. The full codes agreed in all 18. Mapping agreement was assessed separately among Disposition-text encounters with native codes. Sensitivity analyses excluded mapped-only encounters without refitting; counted primary-position G45 as positive, reclassifying 1,066 screened-cohort negatives to yield 4,593 positives; or added 1,569 excluded nonprimary-only stroke encounters as positive and refitted models. Table S13 reports paired matched-specificity comparisons and the separate broader-eligibility analysis.

**Mapping agreement with native coding.** Among 27,924 encounters eligible before diagnosis exclusions, frozen mappings (800 normalized strings, 87 assigned I60–I63) were applied to Disposition EDDIAGNOSIS and HOSPDIAGNOSIS by exact lookup after trimming outer whitespace and lowercasing. Blank or unmatched text was excluded, not classified nonstroke. Mapping assignments did not enter the native coded reference.

Principal agreement samples required matched text and a usable native primary-position diagnosis in the same source. Mapped positivity required a mapped I60–I63 prefix; reference positivity required native I60–I63 at priority 1. Agreement and positive-class agreement used Wilson 95% intervals. Each source-specific sample had one matched Disposition row per encounter; ED and hospital samples could overlap. We also excluded encounters with

I60–I63 only outside priority 1 in that source and examined secondary diagnosis codes in mapped-positive/primary-coded-negative pairs (Table S2).

**Diagnosis availability.** Assessment used 27,924 encounters after system-window and documented-screen-result restrictions, before diagnosis exclusions. Requiring a nonblank standardized hospital destination (EDISPOSITION_01) for the primary diagnosis-availability analysis left 25,352 encounters, including 21,882 with diagnoses. Hospital $\times$ calendar year $\times$ EMS system defined 179 observed strata across 74 hospitals, three years, and ten systems. Exposures were any-positive screening and explicit impression; the outcome was diagnosis availability. Mantel–Haenszel odds ratios used Robins–Breslow–Greenland log-scale intervals. Risk differences used weights $n_{1s}n_{0s}/n_s$, where $n_{1s}$ and $n_{0s}$ are exposed and unexposed counts and $n_s$ their total in stratum $s$. Constant-outcome strata contributed when both exposure groups were present. Cochran–Mantel–Haenszel (CMH) tests required variable exposure and availability, without continuity correction or zero-cell addition. Table S5 reports crude and stratified estimates.

#### Additional Methods 2. Stroke-screen results and missing data

Screening predictors were Cincinnati Prehospital Stroke Scale (CPSS), Los Angeles Prehospital Stroke Screen (LAPSS), Miami Emergency Neurologic Deficit Exam (MEND), FAST, and Other Stroke Scale Type. The records follow National Emergency Medical Services Information System (NEMSIS) v3.4. The extract was exported with v3.5 value labels, under which the v3.4 F.A.S.T. code (3330013) appears as FAST-ED; we classified these assessments as FAST.[11, 24] Table S3 gives harmonized assessment counts and encounter-level categories. System information identified RACE as a primary screen in two agencies and VAN as a large-vessel-occlusion (LVO) severity assessment alongside CPSS in another. Other Stroke Scale Type was therefore not uniformly LVO-oriented and did not identify individual instruments. Its positive results contributed to any-positive screening.

Recorded results were Positive, Negative, and Non-Conclusive. Encounter status followed positive, nonconclusive, then negative precedence: 7,829, 338, and 12,146 encounters, including 2,786, 80, and 661 strokes, respectively. Every included encounter had a documented overall result. Any-positive status defined the binary comparator.

Models used five categorical screening predictors, distinct from the any-positive comparator (Table S3). The other-scale predictor retained result combinations; any positive component made the comparator positive. The 110 named-scale records without results remained in the inventory because their encounters had another documented result, but contributed no result themselves. A missing result did not override an interpretable result for the same scale.

Measurement summaries use observed pre-imputation values and field-specific missingness (Table S4). Scale-specific “Not Done” denotes no interpretable result, including an absent assessment or a scale name without a result; it does not establish nonperformance. Absent binary findings do not imply a completed negative examination.

We also evaluated a broader definition of a positive screen that included nonconclusive results (Table S7).

#### Additional Methods 3. Definition of a recorded stroke impression

Stroke impression was positive when the primary (eSituation.11) or any secondary impression (eSituation.12) matched a value below. Protocol, complaint, acuity, and symptom-assessment fields were excluded.

| Qualifying clinician impression value |
| --- |
| Cerebral infarction |
| Cerebral infarction due to embolism of unspecified cerebral artery |
| Cerebral infarction due to unspecified occlusion or stenosis of right middle cerebral artery |
| Cerebral infarction due to unspecified occlusion or stenosis of unspecified cerebral artery |
| Cerebral infarction due to unspecified occlusion or stenosis of unspecified vertebral artery |
| Cerebral infarction, unspecified |
| Nontraumatic intracerebral hemorrhage |
| Nontraumatic intracerebral hemorrhage in hemisphere, subcortical |
| Nontraumatic intracerebral hemorrhage, unspecified |
| Nontraumatic intracranial hemorrhage, unspecified |
| Nontraumatic subarachnoid hemorrhage from other intracranial arteries |
| Nontraumatic subarachnoid hemorrhage from unspecified intracranial artery |
| Nontraumatic subarachnoid hemorrhage, unspecified |
| Nontraumatic subdural hemorrhage |
| Nontraumatic subdural hemorrhage, unspecified |
| Other nontraumatic subarachnoid hemorrhage |
| Transient cerebral ischemic attack, unspecified |
| Transient cerebral ischemic attacks and related syndromes |

Qualifying values name I60–I63 conditions or TIA. Isolated neurological signs (e.g., hemiplegia, aphasia, facial weakness, or weakness), late effects, and unlisted cerebrovascular values are excluded. Broader impressions used for extract selection and protocol use may indicate concern beyond this rule.

#### Additional Methods 4. Predictors, model settings, and validation

The 86 structured inputs comprised demographics (4), examination (15), history (23), complaints (23), physiology (16), and screening (5). Complaints (eSituation.04, classified by eSituation.03) describe symptoms reported by the patient or another historian. We excluded clinician-assessed symptoms (eSituation.09 and .10), primary and secondary impressions, related assessment indicators, acuity, and stroke protocol use. The augmented model added only explicit stroke impression. Table S4 lists the inputs and their missingness. Non-vital-sign fields followed the NEMSIS v3.4 dictionary.[11]

Removing all complaints or all screening fields left 63 or 81 structured inputs, respectively. We compared model families using cross-validated predictions at 70% specificity (Table S12). Separate refits excluding recorded race retained all 20,313 encounters, the same folds, and the same model settings (85 structured and 86 augmented inputs, Table S13).

| Model | Settings |
| --- | --- |
| XGBoost | 500 estimators; maximum depth 3; learning rate 0.03; subsample and column sample 0.85; minimum child weight 3; L2 regularization 1; histogram trees; binary logistic objective; training negative/positive ratio as positive weight. |
| CatBoost | 700 iterations; depth 4; learning rate 0.03; log loss; class weights [1, training negative/positive ratio]. |
| LightGBM | 700 estimators; 31 leaves; learning rate 0.03; balanced class weights. |
| Random forest | 500 trees; minimum leaf size 3; square-root feature sampling; balanced-subsample class weights. |
| Logistic regression | L2 penalty; C=1; liblinear solver; balanced class weights; 3,000 maximum iterations. |
| Multilayer perceptron | Hidden layers 64 and 32; rectified linear-unit (ReLU) activation; L2 coefficient $10^{-4}$; batch size 128; initial learning rate $10^{-3}$; early stopping with 15% validation; 300 maximum iterations; no explicit class weighting. |

Each training subset supplied medians for numeric variables and modes for categorical variables. One-hot encoding ignored unseen levels. Logistic regression and multilayer perceptrons used standardized numeric inputs. The base seed was 2026 with deterministic offsets by fit. Within each outer training set, threefold cross-validation selected the threshold with the highest sensitivity subject to an FPR of at most 30%. This cap applies to training predictions. Held-out FPRs can exceed it.

The temporal training set contained 9,978 encounters (1,815 strokes) before July 1, 2022. The test set contained 10,335 encounters (1,712 strokes) from July 1, 2022 through June 30, 2023. Final-fit seeds were 43125 for the structured model and 53125 for the augmented model. In both cross-validation and temporal validation, the same fitted models supplied scores for matched-specificity comparisons and decisions for review at training-selected thresholds (main Table 4).

**Examination findings.** Extremity-motor flags combine eExam.15 locations with eExam.16 Motor Function-Abnormal/Weakness, Motor Function-Absent, or Paralysis across qualifying assessment rows. Right/left flags use recorded side; their union defines overall deficit and exclusive OR defines the unilateral finding in Table S11. Extremity motor deficit was recorded in 5,415 encounters, including 1,766 with stroke. eExam.20 unilateral weakness is the exclusive OR of Weakness-Left Sided and Weakness-Right Sided, excluding hemiplegia. Speech abnormality includes Aphagia, Speech Slurring, and Aphasia. Source-provided min/max physiology was not recalculated from assessment records.

#### Additional Methods 5. Specificity matching, uncertainty, and additional review

Matched-specificity inference uses pooled out-of-fold scores and 2,000 paired encounter resamples within outer folds; cross-validation discrimination intervals use 1,000 samples. Each draw uses the same encounters for outcomes, scores, and rules, re-estimates comparator specificity, and interpolates model sensitivity there. Positive model-minus-rule or augmented-minus-structured sensitivity differences favor the named model. Primary temporal comparisons use 2,000 unstratified paired resamples from the fixed 10,335-encounter test set, with specificity recalculated in each sample (Table S8). Scores remain fixed; tied false-positive rates retain the maximum true-positive rate after standard collinear-point reduction, followed by linear interpolation. These intervals describe evaluation uncertainty conditional on the fitted models and exclude repeated model development, shared training-set dependence, and unknown repeated-patient dependence. Comparative intervals are percentile intervals of paired differences. No equivalence margin or general multiplicity adjustment was specified. Converting an error-rate interval to sensitivity or specificity reverses its endpoints: $[100 - e_{\text{upper}}, 100 - e_{\text{lower}}]$ in percentage units.

For comparisons of individual encounters, we used the deterministic threshold nearest to the overall specificity of clinical impression. An interpolated sensitivity can differ slightly from the fraction detected at this threshold.

**Review after neither field signal was positive.** Let $S$ indicate a positive screen, $I$ a recorded stroke impression, and $M_t$ a structured-model score at or above threshold $t$. The secondary strategy retained all $S \vee I$ positives and added flags where $\neg S \wedge \neg I \wedge M_t$ held. We evaluated the training-selected thresholds and separate illustrative thresholds selected on evaluation scores (Table S17).

The illustrative thresholds limited the model’s FPR among 11,743 nonstrokes without a positive screen, including positive impressions. Additional flags could arise only among the 318 strokes and 10,052 nonstrokes with neither signal. At each conditional FPR target (5%, 10%, 15%, 20%, 30%, and 40%), we reselected the threshold in each paired bootstrap sample. At 20%, 123 of the 318 strokes were flagged (38.7%), along with 1,266 nonstrokes. Strokes accounted for 123 of 1,389 additional flags (8.9%).

A second baseline also retained every encounter with eProtocols.01 equal to Medical-Stroke/TIA. Among encounters with neither positive field signal, 22 strokes and 245 nonstrokes had that protocol. We held model decisions fixed when adding the protocol to the baseline.

#### Additional Methods 6. Presentation, prenotification, and review of discordant screens

**Clinical presentation.** Typical encounters had chief (primary) or secondary eSituation.04 complaints in stroke/TIA, facial-droop, or speech-disturbance clusters, or focal weakness/hemiparesis or numbness/paresthesia values in the prespecified focal-complaint dictionary. eSituation.03 Other rows did not qualify. Remaining encounters, including those without a matched cluster, were nonspecific. A sensitivity analysis used only the first three complaint clusters, omitting focal weakness and numbness. The dictionary contained 10,147 distinct case-sensitive complaint values. Matching was exact and case-sensitive, without substring matching or case normalization; examples below retain separate case variants. Discordance was S=1 and I=0. Discordance and stroke prevalence by presentation used screen-positive encounters; impression sensitivity and specificity used all encounters.

| *Examples from the exact focal complaint-value list* | |
| --- | --- |
| left sided weakness | Left sided weakness |
| Right sided weakness | right sided weakness |
| Left arm weakness | Right arm weakness |
| left arm weakness | right arm weakness |
| Left sided numbness | Right sided numbness |
| left sided numbness | right sided numbness |

**Stroke prenotification.** We required a Yes-Stroke value in eDisposition.24. Notification time came from ETIMES_11 in the disposition source. Arrival and transfer times came from ETIMES_11 and ETIMES_12 in the main source. Timing-confirmed alerts occurred more than 0 and at most 120 minutes before arrival. Separate linear probability models for screen-positive strokes and nonstrokes included impression and agency indicators, with HC3 robust intervals. The alternative model replaced agency indicators with fixed effects for agency and standardized receiving hospital pairs (EDISPOSITION_01). Blank destinations constituted a separate category, although all 7,829 screen-positive encounters had one linked destination. Singleton pairs contributed no within-pair contrast. Pair-level summaries required at least 30 screen-positive encounters with a stroke impression, pooling both outcomes.

**Screening chronology.** We used eVitals.01 on rows with an eVitals.29 result or eVitals.30 scale type. The earliest valid screen time was compared with the earliest valid stroke notification time and with transfer of care. The notification analysis required recorded notification. We assessed the proportion with both times and, among timed pairs, the order of events and median interval, including zero and negative intervals (Table S15).

**Review of discordant screens.** Discordance was $D = S \wedge \neg I$. Each policy retained all positive impressions. We compared accepting every discordant screen with selecting discordant encounters using the structured model, the augmented model, or four alternative impression labels. The label rule required a primary or secondary impression of “Altered mental status, unspecified”, “Weakness”, “Muscle weakness (generalized)”, or “Dizziness and giddiness”. For a given model decision $M$, the rule was $I \vee (D \wedge M)$. We used the original training-selected thresholds without subgroup recalibration.

We counted strokes and nonstrokes added beyond impression, nonstroke flags per added stroke, and overall sensitivity and specificity. We also estimated what fraction of each model’s additions beyond impression came from discordant screens. Each analysis used 2,000 paired resamples, within outer folds for cross-validation and across the fixed temporal test set for temporal validation. We held decisions fixed. Ratios with zero denominators were undefined (Table S16).

#### Additional Methods 7. Model–impression disagreement and subgroup analyses

We evaluated transportability by training on nine agencies and testing on the tenth, rotating the held-out agency. Separately, we compared primary cross-validation scores with impression at each agency’s own specificity using 300 paired, outcome-stratified resamples (Table S10).

We compared strokes identified only by the structured model with those identified only by clinical impression at the threshold matching overall impression specificity (Table S9). Nine indicators were compared: screening positivity, unilateral extremity motor deficit, altered-mental-status complaint, prior cerebrovascular/TIA history, age 18–54, dizziness complaint, headache complaint, facial droop, and speech abnormality. Fisher exact tests used observed denominators without phenotype-specific imputation, with Holm correction across all nine features.

For age, sex, and recorded race and ethnicity, each bootstrap sample re-estimated the threshold matching overall impression specificity. We applied that common threshold to all subgroups without matching specificity again within groups. Comparative intervals required at least 30 strokes and 30 nonstrokes.

#### Additional Methods 8. Class-weight correction and calibration

Class weighting increases stroke-positive influence during training. For each fitted structured XGBoost model, $w_k = n_{0k}/n_{1k}$ is the positive-outcome weight; k indexes a training fold or held-out-system fit, with $n_{0k}$ negative and $n_{1k}$ positive training outcomes. Uncorrected probability $p_k$ is adjusted by

$$\text{logit}(p_k^{\text{corr}}) = \text{logit}(p_k) - \log(w_k), \qquad p_k^{\text{corr}} = \frac{p_k}{w_k(1 - p_k) + p_k}.$$

Transforming thresholds identically preserved classifications. Calibration was reassessed because removing the theoretical weighting offset does not guarantee calibration in regularized finite-sample models. Corrected metrics are point estimates without confidence intervals.

Correction preserves within-model ranks, but different training weights can reorder pooled observations; pooled AUROC/AUPRC were therefore recalculated. Primary matched-specificity analyses use uncorrected scores. Calibration bins compare mean predicted and observed risk with Wilson intervals (Table S18; Figure S1).

### Supplemental Tables

**Table S1.** System-specific windows and final outcome composition

| EMS system | Window start | No. | Positive | Negative | Prevalence, % |
| --- | ---: | ---: | ---: | ---: | ---: |
| Agency A | 2021-01-01 | 993 | 277 | 716 | 27.9 |
| Agency B | 2023-01-01 | 342 | 40 | 302 | 11.7 |
| Agency C | 2023-01-01 | 805 | 177 | 628 | 22.0 |
| Agency D | 2021-01-01 | 3,746 | 617 | 3,129 | 16.5 |
| Agency E | 2021-01-01 | 1,910 | 416 | 1,494 | 21.8 |
| Agency F | 2023-01-01 | 912 | 179 | 733 | 19.6 |
| Agency G | 2021-01-01 | 913 | 195 | 718 | 21.4 |
| Agency H | 2023-01-01 | 136 | 41 | 95 | 30.1 |
| Agency I | 2021-01-01 | 1,144 | 268 | 876 | 23.4 |
| Agency J | 2021-01-01 | 9,412 | 1,317 | 8,095 | 14.0 |

All windows end June 30, 2023. Agency labels anonymize EMS reporting systems and do not denote patient residence. Counts describe the final screened cohort, not source-population diagnosis availability.

**Table S2.** Mapped stroke status versus source-specific native diagnoses

| *Coverage before the primary-position restriction* | ED | Hospital |
| --- | ---: | ---: |
| Same-source native coding | 17,441 | 10,187 |
| Nonblank same-source Disposition text | 11,347 | 7,575 |
| Dictionary-matched text | 9,461 | 6,086 |
| Dictionary coverage of nonblank text, % | 83.38 | 80.34 |

Validation starts with 27,924 eligible encounters; 25,012 had Disposition records. Coverage uses nonblank text records with usable same-source coding. The predefined mapping contains 800 normalized strings, 87 assigned I60–I63. Exact lookup followed removal of outer spaces and conversion to lowercase; unmatched strings were excluded, not classified nonstroke.

| Reference population | No. | TP | FP | TN | FN | Agreement, % (95% CI) |
| --- | ---: | ---: | ---: | ---: | ---: | ---: |
| *ED* | | | | | | |
| At least one primary-position code | 9,384 | 830 | 64 | 8,429 | 61 | 98.67 (98.42–98.88) |
| Also exclude nonprimary-only stroke | 8,935 | 830 | 0 | 8,044 | 61 | 99.32 (99.12–99.47) |
| *Hospital* | | | | | | |
| At least one primary-position code | 6,086 | 1,464 | 140 | 4,403 | 79 | 96.40 (95.90–96.84) |
| Also exclude nonprimary-only stroke | 5,117 | 1,464 | 0 | 3,574 | 79 | 98.46 (98.08–98.76) |

TP/FP/TN/FN compare mapped stroke with native I60–I63 coding at priority 1 in the same source, not adjudicated stroke. Disposition rows are distinct encounters within each source-specific sample; ED and hospital samples can overlap. Requiring any primary-position diagnosis excludes 77 matched ED encounters and no matched hospital encounters. The further exclusion of encounters with stroke codes only outside priority 1 follows that source, not the cohort’s combined-source outcome rule. Intervals are Wilson 95% estimates.

| *Primary-position reference sample* | Positive agreement, % (95% CI) | Negative agreement, % (95% CI) | Mapped-positive agreement, % (95% CI) |
| --- | ---: | ---: | ---: |
| ED | 93.15 (91.30–94.63) | 99.25 (99.04–99.41) | 92.84 (90.96–94.35) |
| Hospital | 94.88 (93.66–95.87) | 96.92 (96.37–97.38) | 91.27 (89.79–92.56) |

Positive agreement is TP/(TP+FN), negative agreement TN/(TN+FP), and mapped-positive agreement TP/(TP+FP). All 64 ED and 140 hospital mapped-positive/primary-coded-negative pairs contained secondary-position I60–I63 (priority $\geq 2$); none had only unranked stroke coding or lacked nonprimary stroke coding. Zero FP after exclusion is conditional on this restricted reference sample, not evidence of perfect mapping. Agreement does not establish performance for unmatched strings or encounters without native codes.

**Table S3.** Stroke-screen assessments and predictors: A. Assessment records

| Scale | Positive | Negative | Nonconclusive | Missing result |
|---|---:|---:|---:|---:|
| Cincinnati/CPSS | 3,809 | 6,916 | 0 | 18 |
| MEND | 132 | 645 | 572 | 1 |
| LAPSS | 277 | 999 | 0 | 1 |
| FAST | 521 | 385 | 0 | 3 |
| Other Stroke Scale Type | 4,904 | 6,251 | 187 | 87 |
| Total | 9,643 | 15,196 | 759 | 110 |

Counts allow repeated assessments: 25,598 records with known results and 110 named-scale records with missing results, from 20,313 included encounters. FAST includes assessments labeled FAST-ED in the extract. Other Stroke Scale Type does not identify the instrument. A missing-result assessment can belong to an included encounter with another documented result; these are not 110 excluded encounters.

**Table S3.** Stroke-screen assessments and predictors: B. Encounter categories

| Category | Overall | Stroke-positive | Nonstroke |
|---|---:|---:|---:|
| *Cincinnati* | | | |
| Negative | 6,916 (34.0) | 293 (8.3) | 6,623 (39.5) |
| Not Done | 9,588 (47.2) | 1,837 (52.1) | 7,751 (46.2) |
| Positive | 3,809 (18.8) | 1,397 (39.6) | 2,412 (14.4) |
| *FAST* | | | |
| Negative | 385 (1.9) | 31 (0.9) | 354 (2.1) |
| Not Done | 19,407 (95.5) | 3,298 (93.5) | 16,109 (96.0) |
| Positive | 521 (2.6) | 198 (5.6) | 323 (1.9) |
| *LAPSS* | | | |
| Negative | 999 (4.9) | 175 (5.0) | 824 (4.9) |
| Not Done | 19,037 (93.7) | 3,235 (91.7) | 15,802 (94.1) |
| Positive | 277 (1.4) | 117 (3.3) | 160 (1.0) |
| *MEND* | | | |
| Negative | 645 (3.2) | 38 (1.1) | 607 (3.6) |
| Non-Conclusive | 572 (2.8) | 194 (5.5) | 378 (2.3) |
| Not Done | 18,964 (93.4) | 3,237 (91.8) | 15,727 (93.7) |
| Positive | 132 (0.6) | 58 (1.6) | 74 (0.4) |
| *Other stroke scales (combined results)* | | | |
| Negative | 6,163 (30.3) | 681 (19.3) | 5,482 (32.7) |
| Negative+Non-Conclusive | 5 (0.0) | 2 (0.1) | 3 (0.0) |
| Negative+Positive | 54 (0.3) | 9 (0.3) | 45 (0.3) |
| Non-Conclusive | 146 (0.7) | 78 (2.2) | 68 (0.4) |
| Non-Conclusive+Positive | 36 (0.2) | 13 (0.4) | 23 (0.1) |
| Not Done | 9,271 (45.6) | 986 (28.0) | 8,285 (49.4) |
| Positive | 4,638 (22.8) | 1,758 (49.8) | 2,880 (17.2) |

No. (%) of 20,313 encounters: 3,527 stroke-positive and 16,786 nonstroke. FAST includes assessments labeled FAST-ED in the extract. Other-scale combinations do not identify instruments or roles. Not Done means no interpretable result for that scale, including absent assessments or a scale name without a result; it does not establish nonperformance. Every included encounter has a result for at least one screen. Combined-result categories were retained for prediction; any-positive screening is a separate rule.

**Table S4.** Model predictors and missing values before imputation

| No. | Input before encoding | Domain | Type | All<br>$n = 20,313$ | Stroke<br>$n = 3,527$ | Nonstroke<br>$n = 16,786$ |
|---:|---|---|---|---:|---:|---:|
| 1 | ePatient13: Gender | Demographics | Cat. | — | — | — |
| 2 | ePatient15: Age | Demographics | Num. | — | — | — |
| 3 | eExam01: Body_Weight | Demographics | Num. | 10,271 (50.56) | 1,745 (49.48) | 8,526 (50.79) |
| 4 | ePatient 14: Race | Demographics | Cat. | — | — | — |
| 5 | eSituation08: Organ_System | Complaints | Cat. | 1,220 (6.01) | 278 (7.88) | 942 (5.61) |
| 6 | eHistory08: n_history_items | History | Num. | — | — | — |
| 7 | eHistory08: RF_PriorStroke_TIA_CVD | History | Cat. | — | — | — |
| 8 | eHistory08: RF_AtrialFib_Flutter | History | Cat. | — | — | — |
| 9 | eHistory08: RF_Coronary_MI_HF | History | Cat. | — | — | — |
| 10 | eHistory08: RF_Valvular_Structural | History | Cat. | — | — | — |
| 11 | eHistory08: RF_Carotid_PVD_Athero | History | Cat. | — | — | — |
| 12 | eHistory08: RF_Hypertension | History | Cat. | — | — | — |
| 13 | eHistory08: RF_Diabetes | History | Cat. | — | — | — |
| 14 | eHistory08: RF_Dyslipidemia | History | Cat. | — | — | — |
| 15 | eHistory08: RF_Obesity | History | Cat. | — | — | — |
| 16 | eHistory08: RF_CKD_ESRD | History | Cat. | — | — | — |
| 17 | eHistory08: RF_Coagulopathy_VTE | History | Cat. | — | — | — |
| 18 | eHistory08: RF_SickleCell | History | Cat. | — | — | — |
| 19 | eHistory08: RF_SleepApnea | History | Cat. | — | — | — |
| 20 | eHistory08: RF_Smoking_Tobacco | History | Cat. | — | — | — |
| 21 | eHistory08: n_risk_factor_categories | History | Num. | — | — | — |
| 22 | eHistory08: DOM_Cerebrovascular | History | Cat. | — | — | — |
| 23 | eHistory08: DOM_Cardiovascular | History | Cat. | — | — | — |
| 24 | eHistory08: DOM_Metabolic | History | Cat. | — | — | — |
| 25 | eHistory08: DOM_Renal | History | Cat. | — | — | — |
| 26 | eHistory08: DOM_Hematologic | History | Cat. | — | — | — |
| 27 | eHistory08: DOM_Lifestyle | History | Cat. | — | — | — |
| 28 | eHistory08: n_risk_domains | History | Num. | — | — | — |
| 29 | eVitals: Systolic_BP (Min) | Physiology | Num. | 52 (0.26) | 12 (0.34) | 40 (0.24) |
| 30 | eVitals: Systolic_BP (Max) | Physiology | Num. | 52 (0.26) | 12 (0.34) | 40 (0.24) |
| 31 | eVitals: Diastolic_BP (Min) | Physiology | Num. | 82 (0.40) | 16 (0.45) | 66 (0.39) |
| 32 | eVitals: Diastolic_BP (Max) | Physiology | Num. | 605 (2.98) | 110 (3.12) | 495 (2.95) |
| 33 | eVitals: Blood_Glucose (Min) | Physiology | Num. | 1,766 (8.69) | 170 (4.82) | 1,596 (9.51) |
| 34 | eVitals: Blood_Glucose (Max) | Physiology | Num. | 1,792 (8.82) | 172 (4.88) | 1,620 (9.65) |
| 35 | eVitals: GCS_Eye (Min) | Physiology | Cat. | 5 (0.02) | 0 (0.00) | 5 (0.03) |
| 36 | eVitals: GCS_Eye (Max) | Physiology | Cat. | 5 (0.02) | 0 (0.00) | 5 (0.03) |
| 37 | eVitals: GCS_Verbal (Min) | Physiology | Cat. | 5 (0.02) | 0 (0.00) | 5 (0.03) |
| 38 | eVitals: GCS_Verbal (Max) | Physiology | Cat. | 5 (0.02) | 0 (0.00) | 5 (0.03) |
| 39 | eVitals: GCS_Motor (Min) | Physiology | Cat. | 5 (0.02) | 0 (0.00) | 5 (0.03) |
| 40 | eVitals: GCS_Motor (Max) | Physiology | Cat. | 5 (0.02) | 0 (0.00) | 5 (0.03) |
| 41 | eVitals: GCS_Total (Min) | Physiology | Num. | 5 (0.02) | 0 (0.00) | 5 (0.03) |
| 42 | eVitals: GCS_Total (Max) | Physiology | Num. | 5 (0.02) | 0 (0.00) | 5 (0.03) |
| 43 | eVitals: AVPU (Min) | Physiology | Cat. | — | — | — |
| 44 | eVitals: AVPU (Max) | Physiology | Cat. | — | — | — |
| 45 | eExam06: Asymmetric Smile or Droop | Examination | Cat. | — | — | — |

Continued on next page

*Table S4 (continued)*

| No. | Input before encoding | Domain | Type | All<br>$n = 20,313$ | Stroke<br>$n = 3,527$ | Nonstroke<br>$n = 16,786$ |
|---|---|---|---|---|---|---|
| 46 | eExam20: Hemiplegia_Bilateral | Examination | Cat. | — | — | — |
| 47 | eExam20: Hemiplegia_Unilateral | Examination | Cat. | — | — | — |
| 48 | eExam20: Weakness_Bilateral | Examination | Cat. | — | — | — |
| 49 | eExam20: Weakness_Unilateral | Examination | Cat. | — | — | — |
| 50 | eExam20: Facial_Weakness_Bilateral | Examination | Cat. | — | — | — |
| 51 | eExam20: Facial_Weakness_Unilateral | Examination | Cat. | — | — | — |
| 52 | eExam20: Speech_Abnormality | Examination | Cat. | — | — | — |
| 53 | eExam20: Strength_Asymmetric | Examination | Cat. | — | — | — |
| 54 | eExam20: Seizures&Tremors | Examination | Cat. | — | — | — |
| 55 | eExam20: Motor&Coordination_Abnormality | Examination | Cat. | — | — | — |
| 56 | eSituation04: Stroke_CVA_TIA (Chief) | Complaints | Cat. | — | — | — |
| 57 | eSituation04: Stroke_CVA_TIA (Secondary) | Complaints | Cat. | — | — | — |
| 58 | eSituation04: Facial_Droop (Chief) | Complaints | Cat. | — | — | — |
| 59 | eSituation04: Facial_Droop (Secondary) | Complaints | Cat. | — | — | — |
| 60 | eSituation04: Speech_Disturbance (Chief) | Complaints | Cat. | — | — | — |
| 61 | eSituation04: Speech_Disturbance (Secondary) | Complaints | Cat. | — | — | — |
| 62 | eSituation04: Weakness_Hemiparesis (Chief) | Complaints | Cat. | — | — | — |
| 63 | eSituation04: Weakness_Hemiparesis (Secondary) | Complaints | Cat. | — | — | — |
| 64 | eSituation04: Numbness_Paresthesia (Chief) | Complaints | Cat. | — | — | — |
| 65 | eSituation04: Numbness_Paresthesia (Secondary) | Complaints | Cat. | — | — | — |
| 66 | eSituation04: AMS_Confusion (Chief) | Complaints | Cat. | — | — | — |
| 67 | eSituation04: AMS_Confusion (Secondary) | Complaints | Cat. | — | — | — |
| 68 | eSituation04: Dizziness_Balance (Chief) | Complaints | Cat. | — | — | — |
| 69 | eSituation04: Dizziness_Balance (Secondary) | Complaints | Cat. | — | — | — |
| 70 | eSituation04: Headache (Chief) | Complaints | Cat. | — | — | — |
| 71 | eSituation04: Headache (Secondary) | Complaints | Cat. | — | — | — |
| 72 | eSituation04: Vision_Gaze (Chief) | Complaints | Cat. | — | — | — |
| 73 | eSituation04: Vision_Gaze (Secondary) | Complaints | Cat. | — | — | — |
| 74 | eSituation04: Seizures (Chief) | Complaints | Cat. | — | — | — |
| 75 | eSituation04: Seizures (Secondary) | Complaints | Cat. | — | — | — |
| 76 | eSituation04: Syncope (Chief) | Complaints | Cat. | — | — | — |
| 77 | eSituation04: Syncope (Secondary) | Complaints | Cat. | — | — | — |
| 78 | eVitals29: MEND | Screening | Cat. | — | — | — |
| 79 | eVitals29: LAPSS | Screening | Cat. | — | — | — |
| 80 | eVitals29: FAST | Screening | Cat. | — | — | — |
| 81 | eVitals29: Cincinnati | Screening | Cat. | — | — | — |
| 82 | eVitals29: LVO | Screening | Cat. | — | — | — |
| 83 | eExam15&16: Extremity_Motor_Right | Examination | Cat. | — | — | — |
| 84 | eExam15&16: Extremity_Motor_Left | Examination | Cat. | — | — | — |
| 85 | eExam15&16: Extremity_Motor_Deficit | Examination | Cat. | — | — | — |
| 86 | eExam15&16: Sensation_Deficit | Examination | Cat. | — | — | — |
| 87 | eSituation11&12: Stroke_Impression | Impression | Cat. | — | — | — |

The structured model uses inputs 1–86. The augmented model adds only input 87. Cat. indicates categorical and Num., numeric. The last three columns give missing counts (%) before imputation. A dash indicates no missing values. Absent indicators and scale-specific “Not Done” categories are coded values. The eVitals29 input named LVO represents Other Stroke Scale Type. FAST includes assessments labeled FAST-ED in the extract. BP indicates blood pressure, GCS, Glasgow Coma Scale, and AVPU, Alert, response to Voice, response to Pain, or Unresponsive.

**Table S5.** Diagnosis availability among eligible screened encounters before outcome exclusions

| Population | Exposure | No. | Diagnosed | Exposed availability, % | Unexposed availability, % | Crude OR |
| :--- | ---: | ---: | ---: | ---: | ---: | ---: |
| All screened eligible encounters | Screen positive | 27,924 | 21,882 | 86.28 | 73.80 | 2.233 |
| Nonblank hospital destination | Screen positive | 25,352 | 21,882 | 87.27 | 85.68 | 1.145 |
| All screened eligible encounters | Stroke/TIA impression | 27,924 | 21,882 | 85.35 | 73.09 | 2.146 |
| Nonblank hospital destination | Stroke/TIA impression | 25,352 | 21,882 | 87.30 | 85.46 | 1.170 |

Before diagnosis exclusions, 27,924 eligible encounters with documented screen results included 21,882 (78.36%) with diagnoses. A standardized hospital destination was recorded for 25,352 (90.79%), including all 21,882 encounters with diagnoses. None of the 2,572 encounters without a recorded destination had diagnoses. Positive screening and explicit stroke/TIA impression are recorded indicators of clinical concern; these analyses cannot establish that diagnoses were missing at random.

**Table S5.** Associations with diagnosis availability stratified by hospital, year, and agency (continued)

| Exposure | No. | Informative strata | Common OR (95% CI) | Risk difference, pp | CMH p |
| :--- | ---: | ---: | ---: | ---: | ---: |
| Screen positive | 25,352 | 83 | 1.028 (0.944 to 1.120) | 0.27 | 0.520 |
| Stroke/TIA impression | 25,352 | 84 | 1.048 (0.964 to 1.139) | 0.46 | 0.272 |

Analyses include 179 hospital-by-year-by-agency strata across 74 hospitals, three years, and ten agencies among encounters with a recorded standardized destination. Common odds ratios use Mantel–Haenszel estimation with Robins–Breslow–Greenland log-scale intervals. Risk differences use $n_{1s}n_{0s}/n_s$ weights, including strata with constant diagnosis availability when both exposure groups are present. CMH tests are uncorrected, with no zero-cell addition. Both exposure groups occur in 111 strata for screening and 114 for impression. Null associations do not establish that missing diagnoses are ignorable.

**Table S6.** Field-indicator overlap and joint model decisions

| Screen / protocol | Impression | Model | Stroke-positive, No. (%) | Nonstroke, No. (%) |
| --- | ---: | ---: | ---: | ---: |
| *A. Field-indicator overlap (model column not applicable)* | | | | |
| Positive | Positive | — | 2,691 (76.3) | 4,278 (25.5) |
| Positive | Negative | — | 95 (2.7) | 765 (4.6) |
| Unflagged | Positive | — | 423 (12.0) | 1,691 (10.1) |
| Unflagged | Negative | — | 318 (9.0) | 10,052 (59.9) |
| *B. Training-selected structured XGBoost decisions* | | | | |
| Unflagged | Negative | Negative | 281 | 9,759 |
| Unflagged | Negative | Positive | 37 | 293 |
| Unflagged | Positive | Negative | 152 | 1,001 |
| Unflagged | Positive | Positive | 271 | 690 |
| Positive | Negative | Negative | 13 | 383 |
| Positive | Negative | Positive | 82 | 382 |
| Positive | Positive | Negative | 80 | 552 |
| Positive | Positive | Positive | 2,611 | 3,726 |
| *C. Protocol overlap among model additions beyond screen OR impression* | | | | |
| Stroke/TIA protocol | — | — | 3 | 35 |
| No protocol | — | — | 34 | 258 |
| Total additions | — | — | 37 | 293 |

Panel A gives No. (% of outcome stratum); Panels B and C give counts. Of 318 strokes unflagged by both field signals, 22 had a stroke/TIA protocol. Model decisions use training-fold-selected 30%-cap thresholds, not impression-FPR matching. Of 37 added strokes, 3 (8.1%; 95% CI, 0.0–18.0) had a protocol; the other 34 lacked all three recorded signals, which does not establish absent clinical recognition. Panel B uses the structured model. Unflagged screens were negative or nonconclusive. A negative impression denotes no qualifying stroke or TIA impression.

**Table S7.** Matched-specificity comparisons and paired differences between models

| Predictor set / comparator | Model sensitivity, % (95% CI) | Sensitivity gain / direct difference, pp (95% CI) | Matched specificity, % |
| --- | ---: | ---: | ---: |
| *Screen AND impression* | | | |
| Structured | 80.56 (79.11 to 81.81) | 4.26 (2.96–5.44) | 74.51 |
| Structured + impression | 81.38 (80.00 to 82.72) | 5.09 (3.74–6.38) | 74.51 |
| Complaint-free | 78.72 (77.24 to 80.24) | 2.42 (1.19–3.71) | 74.51 |
| *Screen* | | | |
| Structured | 84.91 (83.71 to 86.09) | 5.92 (4.76–7.11) | 69.96 |
| Structured + impression | 85.09 (83.80 to 86.35) | 6.10 (4.78–7.45) | 69.96 |
| Complaint-free | 83.12 (81.80 to 84.37) | 4.13 (3.06–5.20) | 69.96 |
| *Impression* | | | |
| Structured | 88.59 (87.55 to 89.68) | 0.30 (−0.68 to 1.41) | 64.44 |
| Structured + impression | 89.53 (88.51 to 90.50) | 1.24 (0.60–1.89) | 64.44 |
| Complaint-free | 87.12 (85.88 to 88.23) | −1.17 (−2.36 to −0.08) | 64.44 |
| *Screen OR impression* | | | |
| Structured | 90.70 (89.75 to 91.61) | −0.28 (−1.16 to 0.59) | 59.88 |
| Structured + impression | 91.82 (90.88 to 92.68) | 0.84 (0.23–1.39) | 59.88 |
| Complaint-free | 89.31 (88.22 to 90.30) | −1.67 (−2.70 to −0.74) | 59.88 |
| *Broader-screen sensitivity: positive or nonconclusive result* | | | |
| Structured | 86.24 (84.89 to 87.38) | 4.98 (3.72–6.16) | 68.42 |
| Structured + impression | 86.44 (85.25 to 87.59) | 5.19 (3.99–6.39) | 68.42 |
| *Direct comparisons at the specificity of each field rule* | | | |
| *Structured + impression minus structured* | | | |
| Screen AND impression | — | 0.83 (−0.08 to 1.82) | 74.51 |
| Screen | — | 0.19 (−0.74 to 1.09) | 69.96 |
| Impression | — | 0.94 (0.08 to 1.71) | 64.44 |
| Screen OR impression | — | 1.12 (0.39 to 1.81) | 59.88 |
| *Complaint-free minus structured* | | | |
| Screen AND impression | — | −1.84 (−2.81 to −0.78) | 74.51 |
| Screen | — | −1.79 (−2.68 to −0.99) | 69.96 |
| Impression | — | −1.47 (−2.23 to −0.79) | 64.44 |
| Screen OR impression | — | −1.39 (−2.11 to −0.72) | 59.88 |

Positive differences favor the listed model: model minus rule sensitivity in the upper blocks and comparison-model minus structured sensitivity in the direct comparisons. Intervals use 2,000 paired encounter resamples within outer folds, with comparator specificity re-estimated in each sample. Main Table 2 reports the primary comparisons. The broader-screen rule adds nonconclusive results; every included encounter has a documented result. The complaint-free model excludes all 23 complaint predictors. No equivalence margin was specified.

**Table S8.** Temporal sensitivity comparisons at matched specificity

| Comparison | Rule specificity, % | Rule sensitivity, % | Model sensitivity, % (95% CI) | Sensitivity gain / direct difference, pp (95% CI) |
| --- | ---: | ---: | ---: | ---: |
| Structured vs Screen AND impression | 76.12 | 76.34 | 78.04 (76.02 to 80.49) | 1.69 (−0.18 to 4.12) |
| Structured + impression vs Screen AND impression | 76.12 | 76.34 | 78.95 (77.02 to 81.03) | 2.60 (0.67 to 4.62) |
| Structured vs Screen | 71.29 | 79.21 | 82.67 (80.82 to 84.69) | 3.46 (1.57 to 5.32) |
| Structured + impression vs Screen | 71.29 | 79.21 | 84.29 (82.18 to 86.21) | 5.09 (2.82 to 7.05) |
| Structured vs Impression | 65.43 | 88.49 | 87.58 (85.92 to 89.29) | −0.91 (−2.44 to 0.76) |
| Structured + impression vs Impression | 65.43 | 88.49 | 89.44 (87.85 to 90.87) | 0.94 (−0.18 to 2.10) |
| Structured vs Screen OR impression | 60.59 | 91.36 | 90.20 (88.73 to 91.63) | −1.15 (−2.40 to 0.12) |
| Structured + impression vs Screen OR impression | 60.59 | 91.36 | 92.11 (90.82 to 93.42) | 0.76 (−0.17 to 1.68) |
| *Direct sensitivity difference: augmented minus structured (pp)* | | | | |
| Screen AND impression | — | — | — | 0.91 (−0.75 to 2.20) |
| Screen | — | — | — | 1.63 (0.12 to 2.99) |
| Impression | — | — | — | 1.85 (0.59 to 2.96) |
| Screen OR impression | — | — | — | 1.91 (0.96 to 2.91) |

Training: 9,978 encounters (1,815 strokes; 8,163 nonstrokes), January 1, 2021–June 30, 2022. Testing: 10,335 (1,712 strokes; 8,623 nonstrokes), July 1, 2022–June 30, 2023, including 49 screen-positive/impression-negative strokes and 417 nonstrokes. These periods partition the primary cohort. Four agencies entered only in 2023, partly intertwining time and geography. The same primary chronological model scores supply main Table 4 and temporal targeted review. Intervals use 2,000 paired unstratified test-set resamples with scores fixed, comparator specificity re-estimated, and model sensitivity interpolated at that specificity. All estimates had 2,000 valid draws. Positive differences favor the model; direct differences are augmented minus structured sensitivity. Intervals describe conditional evaluation uncertainty; no equivalence margin or multiplicity adjustment was specified.

**Table S9.** Clinical features of strokes identified only by the structured model or only by impression

| Feature | Model only n=164 | Impression only n=154 | Fisher p | Holm p |
| --- | ---: | ---: | ---: | ---: |
| Screen positive | 88 (53.7) | 39 (25.3) | $< 0.0001$ | $< 0.0001$ |
| Unilateral extremity motor deficit | 31 (18.9) | 17 (11.0) | 0.060 | 0.300 |
| Altered mental-status complaint | 46 (28.0) | 24 (15.6) | 0.010 | 0.059 |
| Prior cerebrovascular disease or TIA | 28 (17.1) | 53 (34.4) | $< 0.001$ | 0.004 |
| Age 18–54 | 19 (11.6) | 37 (24.0) | 0.005 | 0.034 |
| Dizziness complaint | 12 (7.3) | 9 (5.8) | 0.656 | 1.000 |
| Headache complaint | 17 (10.4) | 18 (11.7) | 0.724 | 1.000 |
| Facial droop | 62 (37.8) | 53 (34.4) | 0.560 | 1.000 |
| Speech abnormality | 64 (39.0) | 52 (33.8) | 0.352 | 1.000 |

Cells are No. (% of observed values). A deterministic threshold matching impression specificity (64.44%) defines partitions: 2,960 jointly detected strokes, 164 model-only, 154 impression-only, and 249 jointly missed. Among nonstrokes, each flags 1,128 missed by the other; both flag 4,841. Holm correction covers nine features. Screen positivity, prior cerebrovascular/TIA history, and ages 18–54 survived correction; altered mental-status complaint ($p=0.0588$) and unilateral motor deficit ($p=0.300$) did not. Among all 413 impression-negative strokes, model detection was 12/52 (23.1%) with dizziness versus 152/361 (42.1%) without, and 17/60 (28.3%) with headache versus 147/353 (41.6%) without.

**Table S10.** Agency-held-out validation and within-agency model–impression comparisons

| EMS agency | No. | AUROC | AUPRC | Specificity, % | Sensitivity, % |
| --- | ---: | ---: | ---: | ---: | ---: |
| Agency A | 993 | 0.766 | 0.545 | 43.85 | 86.28 |
| Agency B | 342 | 0.822 | 0.458 | 46.36 | 92.50 |
| Agency C | 805 | 0.829 | 0.567 | 60.83 | 89.83 |
| Agency D | 3,746 | 0.838 | 0.523 | 61.14 | 89.14 |
| Agency E | 1,910 | 0.815 | 0.536 | 53.68 | 90.87 |
| Agency F | 912 | 0.863 | 0.680 | 80.22 | 76.54 |
| Agency G | 913 | 0.827 | 0.579 | 55.57 | 88.72 |
| Agency H | 136 | 0.766 | 0.553 | 64.21 | 75.61 |
| Agency I | 1,144 | 0.781 | 0.544 | 71.23 | 72.76 |
| Agency J | 9,412 | 0.849 | 0.524 | 84.10 | 71.15 |

Structured XGBoost excludes each evaluated agency from its own development. All ten agencies meet the minimum of 40 stroke-positive and 40 nonstroke encounters. Sensitivity and specificity use transported training-selected thresholds. Agency names are masked consistently throughout.

**Table S10.** Within-agency comparisons using encounter cross-validation (continued)

| EMS agency | Strokes, No. | Impression specificity, % | Impression sensitivity, % | Sensitivity difference, pp (95% CI) |
| --- | ---: | ---: | ---: | ---: |
| Agency A | 277 | 45.81 | 88.09 | −0.72 (−5.42 to 3.61) |
| Agency B | 40 | 34.11 | 95.00 | −1.25 (−10.00 to 5.00) |
| Agency C | 177 | 53.98 | 94.35 | −1.39 (−5.65 to 1.69) |
| Agency D | 617 | 62.54 | 88.65 | 1.03 (−1.43 to 3.08) |
| Agency E | 416 | 49.46 | 89.90 | 2.50 (0.00 to 5.29) |
| Agency F | 179 | 68.62 | 89.39 | −5.87 (−10.61 to −0.56) |
| Agency G | 195 | 59.75 | 87.18 | 2.88 (−2.05 to 7.18) |
| Agency H | 41 | 49.47 | 80.49 | 7.67 (−6.93 to 18.93) |
| Agency I | 268 | 47.49 | 91.04 | −4.32 (−8.96 to 0.94) |
| Agency J | 1,317 | 73.58 | 86.33 | 0.79 (−0.76 to 2.20) |

Primary cross-validation scores versus explicit stroke impression; 300 outcome-stratified paired samples. Differences are model minus impression at matched specificity. These subgroup comparisons are not held-out-agency validation. Model sensitivity was lower in Agency F; all other intervals included zero (Agency E’s lower bound was zero). No multiplicity adjustment was applied.

**Table S11.** A. Structured model versus clinical impression by age, sex, and recorded race and ethnicity

| Group | Strokes | Impression sensitivity, % | Model sensitivity, % | Sensitivity difference, pp (95% CI) | Specificity difference, pp (95% CI) |
|---|---:|---:|---:|---:|---:|
| 18–54 | 491 | 90.22 | 86.56 | −3.67 (−6.84 to −0.82) | 4.24 (3.19 to 5.21) |
| 55–64 | 654 | 87.92 | 88.07 | 0.15 (−1.80 to 2.52) | −2.16 (−3.49 to −0.77) |
| 65–74 | 829 | 87.21 | 88.54 | 1.33 (−0.89 to 3.66) | −0.64 (−1.71 to 0.42) |
| 75–84 | 920 | 86.85 | 89.57 | 2.72 (0.86 to 4.53) | −1.95 (−2.87 to −0.84) |
| 85+ | 633 | 90.68 | 89.26 | −1.42 (−3.49 to 0.91) | 0.89 (−0.33 to 2.04) |
| Female | 1,793 | 88.01 | 87.23 | −0.78 (−2.06 to 0.79) | 1.98 (1.46 to 2.44) |
| Male | 1,734 | 88.58 | 89.97 | 1.38 (−0.12 to 2.79) | −2.74 (−3.37 to −2.00) |
| Asian | 67 | 91.04 | 92.54 | 1.49 (−3.75 to 7.02) | 1.80 (−2.12 to 5.91) |
| Black or African American | 975 | 88.92 | 88.21 | −0.72 (−2.58 to 1.14) | 0.97 (0.20 to 1.75) |
| Hispanic or Latino | 70 | 90.00 | 90.00 | 0.00 (−5.34 to 5.88) | 2.92 (−0.46 to 6.27) |
| White | 2,405 | 87.98 | 88.61 | 0.62 (−0.63 to 1.98) | −0.67 (−1.10 to −0.26) |

One threshold matches overall impression specificity, re-estimated globally in each bootstrap, not by subgroup. Both differences are model minus impression. Intervals use 2,000 paired samples without multiplicity adjustment; groups with fewer than 30 positive or 30 negative encounters have no comparative interval.

**Table S11.** B. Unilateral extremity motor findings by demographic group

| Group | Strokes observed | Nonstrokes observed | Stroke finding, No. (%) | Nonstroke finding, No. (%) | Prevalence ratio |
|---|---:|---:|---:|---:|---:|
| 18–54 | 491 | 3,328 | 242 (49.3) | 429 (12.9) | 3.82 |
| 55–64 | 654 | 2,870 | 290 (44.3) | 385 (13.4) | 3.31 |
| 65–74 | 829 | 3,891 | 321 (38.7) | 425 (10.9) | 3.55 |
| 75–84 | 920 | 3,998 | 336 (36.5) | 379 (9.5) | 3.85 |
| 85+ | 633 | 2,699 | 232 (36.7) | 225 (8.3) | 4.40 |
| American Indian or Alaska Native | 8 | 22 | 2 (25.0) | 5 (22.7) | 1.10 |
| Asian | 67 | 222 | 28 (41.8) | 21 (9.5) | 4.42 |
| Black or African American | 975 | 5,441 | 428 (43.9) | 649 (11.9) | 3.68 |
| Hispanic or Latino | 70 | 445 | 31 (44.3) | 62 (13.9) | 3.18 |
| Native Hawaiian or Other Pacific Islander | 2 | 20 | 2 (100.0) | 3 (15.0) | 6.67 |
| White | 2,405 | 10,636 | 930 (38.7) | 1,103 (10.4) | 3.73 |
| Female | 1,793 | 9,738 | 718 (40.0) | 1,011 (10.4) | 3.86 |
| Male | 1,734 | 7,048 | 703 (40.5) | 832 (11.8) | 3.43 |

Finding counts use observed-value denominators; integer counts were derived from rounded prevalences and denominators. Unilateral extremity motor findings use exclusive OR of right- and left-sided indicators; main Table 1 motor deficit uses either side. Prevalence ratios are descriptive, not independent predictive effects. Race/ethnicity labels are retained as recorded; small groups are descriptive only.

**Table S12.** Model-family and predictor-set comparisons

| Model | AUROC | AUPRC | Sensitivity at 70% specificity, % |
| --- | ---: | ---: | ---: |
| *Screen-only fitted model* | | | |
| XGBoost | 0.788 | 0.397 | 79.58 |
| CatBoost | 0.787 | 0.398 | 79.32 |
| LightGBM | 0.788 | 0.398 | 79.46 |
| Random forest | 0.788 | 0.396 | 79.34 |
| Multilayer perceptron | 0.787 | 0.395 | 78.89 |
| Logistic regression | 0.785 | 0.392 | 78.44 |
| *Fitted impression-only model* | | | |
| XGBoost | 0.758 | 0.324 | 73.95 |
| CatBoost | 0.758 | 0.324 | 73.95 |
| LightGBM | 0.758 | 0.324 | 73.95 |
| Random forest | 0.758 | 0.324 | 73.95 |
| Multilayer perceptron | 0.767 | 0.332 | 74.96 |
| Logistic regression | 0.758 | 0.324 | 73.95 |
| *No screening, clinician impression, or symptom fields* | | | |
| XGBoost | 0.841 | 0.538 | 82.97 |
| CatBoost | 0.841 | 0.538 | 83.11 |
| LightGBM | 0.829 | 0.523 | 80.69 |
| Random forest | 0.836 | 0.522 | 82.07 |
| Multilayer perceptron | 0.836 | 0.522 | 82.34 |
| Logistic regression | 0.837 | 0.518 | 82.74 |
| *Structured* | | | |
| XGBoost | 0.849 | 0.549 | 84.90 |
| CatBoost | 0.849 | 0.550 | 85.08 |
| LightGBM | 0.840 | 0.534 | 82.88 |
| Random forest | 0.845 | 0.535 | 83.89 |
| Multilayer perceptron | 0.845 | 0.534 | 84.42 |
| Logistic regression | 0.849 | 0.534 | 84.94 |
| *Chief stroke complaint removed* | | | |
| XGBoost | 0.845 | 0.543 | 84.09 |
| CatBoost | 0.845 | 0.544 | 83.99 |
| LightGBM | 0.834 | 0.529 | 81.55 |
| Random forest | 0.841 | 0.530 | 83.43 |
| Multilayer perceptron | 0.838 | 0.537 | 82.61 |
| Logistic regression | 0.843 | 0.527 | 84.26 |
| *Entire complaint domain removed* | | | |
| XGBoost | 0.840 | 0.535 | 83.07 |
| CatBoost | 0.839 | 0.534 | 83.09 |
| LightGBM | 0.829 | 0.515 | 80.98 |
| Random forest | 0.835 | 0.520 | 82.53 |
| Multilayer perceptron | 0.835 | 0.531 | 82.03 |
| Logistic regression | 0.837 | 0.521 | 83.09 |
| *Structured + impression* | | | |
| XGBoost | 0.853 | 0.551 | 85.03 |
| CatBoost | 0.854 | 0.554 | 85.23 |
| LightGBM | 0.846 | 0.539 | 84.16 |
| Random forest | 0.851 | 0.537 | 85.09 |
| Multilayer perceptron | 0.850 | 0.537 | 85.27 |
| Logistic regression | 0.854 | 0.540 | 85.80 |

Sensitivity is interpolated at exactly 70% specificity; AUPRC is average precision. Fitted screen-only and impression-only models differ from raw rules. Main Table 2 and Table S7 report paired comparisons.

**Table S13.** Sensitivity analyses at matched specificity in cross-validation

| Field rule and specificity (%) | Rule sensitivity (%) | Structured sensitivity (%) and difference (pp) | Augmented sensitivity (%) and difference (pp) | Augmented minus structured (pp) |
| --- | ---: | ---: | ---: | ---: |
| *Exclude mapped-only diagnoses (18,809 encounters, 3,248 strokes)* | | | | |
| Screen AND impression<br>74.76 | 76.51 | 80.38 (78.92–81.87)<br>3.87 (2.48–5.14) | 81.31 (79.86–82.82)<br>4.80 (3.42–6.16) | 0.93 (−0.05–1.90) |
| Screen<br>70.18 | 79.06 | 84.88 (83.59–86.18)<br>5.81 (4.66–7.02) | 85.28 (83.89–86.63)<br>6.21 (4.85–7.54) | 0.40 (−0.65–1.26) |
| Impression<br>65.10 | 88.15 | 88.43 (87.30–89.61)<br>0.28 (−0.79–1.36) | 89.33 (88.20–90.45)<br>1.19 (0.49–1.82) | 0.91 (0.03–1.75) |
| Screen OR impression<br>60.52 | 90.70 | 90.66 (89.63–91.70)<br>−0.05 (−0.96–0.87) | 91.70 (90.73–92.64)<br>1.00 (0.34–1.54) | 1.04 (0.25–1.76) |
| *Include nonprimary-only stroke codes (21,882 encounters, 5,096 strokes)* | | | | |
| Screen AND impression<br>74.51 | 70.90 | 75.44 (74.23–76.71)<br>4.54 (3.39–5.64) | 75.96 (74.57–77.37)<br>5.06 (3.88–6.25) | 0.52 (−0.36–1.41) |
| Screen<br>69.96 | 73.86 | 79.85 (78.58–81.07)<br>5.99 (4.87–7.01) | 80.69 (79.49–81.79)<br>6.83 (5.64–7.88) | 0.84 (0.02–1.66) |
| Impression<br>64.44 | 84.03 | 84.86 (83.75–86.02)<br>0.83 (−0.17–1.91) | 85.18 (84.16–86.14)<br>1.16 (0.60–1.74) | 0.33 (−0.60–1.17) |
| Screen OR impression<br>59.88 | 86.99 | 87.37 (86.45–88.35)<br>0.38 (−0.34–1.24) | 88.23 (87.34–89.08)<br>1.24 (0.69–1.83) | 0.86 (0.18–1.48) |
| *Include TIA in the outcome (20,313 encounters, 4,593 strokes or TIAs)* | | | | |
| Screen AND impression<br>75.75 | 68.73 | 73.91 (72.43–75.37)<br>5.17 (3.83–6.48) | 76.86 (75.44–78.18)<br>8.12 (6.77–9.33) | 2.95 (1.98–3.89) |
| Screen<br>71.04 | 71.35 | 79.70 (78.45–81.01)<br>8.36 (7.22–9.55) | 82.69 (81.45–83.92)<br>11.34 (10.04–12.66) | 2.99 (2.00–3.95) |
| Impression<br>67.21 | 85.54 | 83.45 (82.32–84.59)<br>−2.09 (−3.21 to −1.03) | 86.39 (85.39–87.41)<br>0.84 (0.22–1.50) | 2.94 (2.09–3.83) |
| Screen OR impression<br>62.51 | 88.16 | 86.43 (85.42–87.45)<br>−1.72 (−2.62 to −0.83) | 89.19 (88.28–90.12)<br>1.03 (0.44–1.57) | 2.76 (1.95–3.56) |
| *Exclude recorded race (20,313 encounters, 3,527 strokes)* | | | | |
| Structured minus screening, pp (95% CI) | | | | 5.78 (4.47–6.95) |
| Structured minus impression, pp (95% CI) | | | | 0.38 (−0.65 to 1.38) |
| Augmented minus impression, pp (95% CI) | | | | 1.25 (0.59–1.90) |

For each model the first line gives sensitivity (%) and the second gives the difference from the field rule in percentage points (pp). The last column compares models directly. Intervals are 95% CIs from 2,000 paired resamples, with specificity re-estimated in each sample. Differences use unrounded estimates.

Exclusion of mapped-only diagnoses removed 1,504 encounters, including 279 strokes. We retained the original stroke-trained scores for this analysis and when counting 1,066 primary-position G45 diagnoses as positive. We refitted both models when adding 1,569 encounters with I60–I63 only outside the primary position and when excluding recorded race. The latter refits retained the same folds and settings, with 85 structured and 86 augmented inputs.

**Table S13.** Broader eligibility and the primary screened cohort (continued)

| Measure | Primary screened cohort | Broader cohort |
| --- | --- | --- |
| Encounters; stroke outcomes | 20,313; 3,527 | 20,784; 3,617 |
| *Documented field rules: sensitivity / specificity (%)* | | |
| Screen AND impression | 76.30 / 74.51 | 74.40 / 75.08 |
| Screen | 78.99 / 69.96 | 77.03 / 70.62 |
| Impression | 88.29 / 64.44 | 87.97 / 64.25 |
| Screen OR impression | 90.98 / 59.88 | 90.60 / 59.79 |
| *Cross-validation: sensitivity gain at matched specificity, pp (95% CI)* | | |
| Structured vs screen AND impression | 4.26 (2.96 to 5.44) | 4.86 (3.41 to 6.32) |
| Augmented vs screen AND impression | 5.09 (3.74 to 6.38) | 5.60 (4.19 to 6.92) |
| Structured vs screen | 5.92 (4.76 to 7.11) | 6.91 (5.63 to 8.12) |
| Augmented vs screen | 6.10 (4.78 to 7.45) | 7.55 (6.14 to 8.88) |
| Structured vs impression | 0.30 (−0.68 to 1.41) | 0.41 (−0.58 to 1.55) |
| Augmented vs impression | 1.24 (0.60 to 1.89) | 1.39 (0.76 to 1.99) |
| Structured vs screen OR impression | −0.28 (−1.16 to 0.59) | −0.13 (−0.95 to 0.89) |
| Augmented vs screen OR impression | 0.84 (0.23 to 1.39) | 1.02 (0.34 to 1.66) |
| *Direct augmented-minus-structured sensitivity gain, pp (95% CI)* | | |
| At impression specificity | 0.94 (0.08 to 1.71) | 0.99 (0.11 to 1.80) |
| At screen OR impression specificity | 1.12 (0.39 to 1.81) | 1.15 (0.35 to 1.79) |
| *Review after neither signal was positive. Added strokes / nonstrokes* | | |
| Training-selected thresholds | 37 / 293 | 50 / 340 |
| 20% conditional-FPR budget | 123 / 1,266 | 129 / 1,239 |
| Protocol-inclusive baseline; training-selected thresholds | 34 / 258 | 33 / 261 |
| *Targeted review in cross-validation. Added strokes and nonstrokes (95% CI)* | | |
| Accept all discordant | 95 (76 to 114)<br>765 (714 to 817) | 95 (77 to 115)<br>765 (712 to 819) |
| Four-label rule | 75 (59 to 93)<br>483 (439 to 526) | 75 (59 to 93)<br>483 (441 to 526) |
| Structured model | 82 (64 to 100)<br>382 (345 to 420) | 78 (62 to 96)<br>386 (348 to 425) |
| Augmented model | 35 (24 to 47)<br>92 (74 to 111) | 34 (23 to 46)<br>88 (70 to 107) |
| Structured minus four-label rule | 7 (−2 to 17)<br>−101 (−138 to −64) | 3 (−7 to 14)<br>−97 (−133 to −62) |

Broader-cohort AUROC and average precision were 0.847 (95% CI, 0.840–0.854) and 0.546 (0.529–0.564) for the structured model and 0.851 (0.845–0.858) and 0.548 (0.531–0.567) for the augmented model (primary results in main Table 4).

Broader eligibility allowed entry through screening, impression, or protocol. Of 20,784 encounters, 20,545 had a scale recorded, including 232 without a result. Of 239 without a screen, 18 entered through impression (2 strokes) and 221 through protocol alone (19 strokes). The populations overlap. Each used its own models, folds, and thresholds. Intervals for sensitivity differences and review outcomes use 2,000 paired resamples within each cohort.

Review after neither signal was positive retained all screen OR impression positives. The protocol-inclusive baseline also retained protocol positives. The 20% conditional target applies to all nonstrokes without a positive screen. Targeted review retained all impression positives and selected among 95 strokes and 765 nonstrokes with discordant screens in each cohort. Two-line cells give strokes above nonstrokes. Paired differences compare strategies within a cohort.

**Table S14.** Screen–impression discordance and impression accuracy by presentation

*A. Discordance among screen-positive encounters*

| Presentation | Outcome | Screen-positive No. | Discordant No. | Discordant, % | Concordant No. |
|---|---:|---:|---:|---:|---:|
| *Primary definition including focal weakness and numbness* | | | | | |
| Typical | Stroke | 2,354 | 38 | 1.6 | 2,316 |
| Typical | Nonstroke | 3,491 | 172 | 4.9 | 3,319 |
| Nonspecific | Stroke | 432 | 57 | 13.2 | 375 |
| Nonspecific | Nonstroke | 1,552 | 593 | 38.2 | 959 |
| *Three-cluster sensitivity analysis* | | | | | |
| Typical | Stroke | 2,076 | 22 | 1.1 | 2,054 |
| Typical | Nonstroke | 3,091 | 129 | 4.2 | 2,962 |
| Nonspecific | Stroke | 710 | 73 | 10.3 | 637 |
| Nonspecific | Nonstroke | 1,952 | 636 | 32.6 | 1,316 |

*B. Impression accuracy across all encounters*

| Presentation | All encounters | TP / strokes | Sensitivity, % | TN / nonstrokes (specificity, %) | Strokes without impression |
|---|---:|---:|---:|---:|---:|
| *Primary definition including focal weakness and numbness* | | | | | |
| Typical | 7,936 | 2,641/2,744 | 96.2 | 743/5,192 (14.3) | 103 |
| Nonspecific | 12,377 | 473/783 | 60.4 | 10,074/11,594 (86.9) | 310 |
| *Three-cluster sensitivity analysis* | | | | | |
| Typical | 6,639 | 2,321/2,366 | 98.1 | 366/4,273 (8.6) | 45 |
| Nonspecific | 13,674 | 793/1,161 | 68.3 | 10,451/12,513 (83.5) | 368 |

*C. Stroke prevalence among screen-positive encounters*

| Presentation | Discordance status | No. | Strokes | Stroke prevalence, % |
|---|---:|---:|---:|---:|
| *Primary definition including focal weakness and numbness* | | | | |
| Typical | discordant | 210 | 38 | 18.1 |
| Typical | concordant | 5,635 | 2,316 | 41.1 |
| Nonspecific | discordant | 650 | 57 | 8.8 |
| Nonspecific | concordant | 1,334 | 375 | 28.1 |
| *Three-cluster sensitivity analysis* | | | | |
| Typical | discordant | 151 | 22 | 14.6 |
| Typical | concordant | 5,016 | 2,054 | 40.9 |
| Nonspecific | discordant | 709 | 73 | 10.3 |
| Nonspecific | concordant | 1,953 | 637 | 32.6 |

Typical presentations have a chief or secondary stroke/TIA, facial-droop, or speech-disturbance complaint, or an exact focal weakness/numbness value under the primary definition. The original three-cluster sensitivity definition excludes the added focal values. All other encounters, including those without a matched cluster, are nonspecific; other complaint rows do not qualify. Discordance is a positive screen without explicit stroke/TIA impression. Panels A and C use screen-positive encounters; panel B uses all encounters.

**Table S15.** Stroke prenotification by recorded impression among screen-positive encounters

| Presentation | Outcome / endpoint | With impression, notified / No. (%) | Without impression, notified / No. (%) | Adjusted difference, pp (95% CI) | Systems or pairs |
| --- | --- | --- | --- | --- | --- |
| All | Stroke; Recorded | 1,981/2,691 (73.6) | 14/95 (14.7) | 62.40 (54.27–70.53) | 10 / 9 |
| All | Stroke; Timing-confirmed | 1,962/2,691 (72.9) | 14/95 (14.7) | 61.51 (53.43–69.60) | 10 / 9 |
| All | Nonstroke; Recorded | 2,961/4,278 (69.2) | 75/765 (9.8) | 59.23 (56.56–61.90) | 10 / 10 |
| All | Nonstroke; Timing-confirmed | 2,934/4,278 (68.6) | 74/765 (9.7) | 58.70 (56.04–61.36) | 10 / 10 |
| Typical | Stroke; Recorded | 1,712/2,316 (73.9) | 1/38 (2.6) | 76.37 (68.92–83.82) | 10 / 8 |
| Typical | Stroke; Timing-confirmed | 1,695/2,316 (73.2) | 1/38 (2.6) | 75.41 (68.06–82.76) | 10 / 8 |
| Typical | Nonstroke; Recorded | 2,333/3,319 (70.3) | 23/172 (13.4) | 59.37 (53.51–65.23) | 10 / 8 |
| Typical | Nonstroke; Timing-confirmed | 2,313/3,319 (69.7) | 23/172 (13.4) | 58.58 (52.75–64.40) | 10 / 8 |
| Nonspecific | Stroke; Recorded | 269/375 (71.7) | 13/57 (22.8) | 50.60 (37.67–63.53) | 9 / 9 |
| Nonspecific | Stroke; Timing-confirmed | 267/375 (71.2) | 13/57 (22.8) | 49.99 (37.12–62.85) | 9 / 9 |
| Nonspecific | Nonstroke; Recorded | 628/959 (65.5) | 52/593 (8.8) | 56.50 (52.63–60.37) | 10 / 10 |
| Nonspecific | Nonstroke; Timing-confirmed | 621/959 (64.8) | 51/593 (8.6) | 55.93 (52.05–59.80) | 10 / 10 |
| Three clusters, typical | Stroke; Recorded | 1,530/2,054 (74.5) | 1/22 (4.5) | 79.15 (68.27–90.02) | 10 / 5 |
| Three clusters, typical | Stroke; Timing-confirmed | 1,514/2,054 (73.7) | 1/22 (4.5) | 77.96 (67.18–88.73) | 10 / 5 |
| Three clusters, typical | Nonstroke; Recorded | 2,091/2,962 (70.6) | 20/129 (15.5) | 59.28 (52.20–66.35) | 10 / 8 |
| Three clusters, typical | Nonstroke; Timing-confirmed | 2,072/2,962 (70.0) | 20/129 (15.5) | 58.41 (51.38–65.44) | 10 / 8 |
| Three clusters, nonspecific | Stroke; Recorded | 451/637 (70.8) | 13/73 (17.8) | 54.69 (44.34–65.04) | 9 / 9 |
| Three clusters, nonspecific | Stroke; Timing-confirmed | 448/637 (70.3) | 13/73 (17.8) | 54.15 (43.83–64.48) | 9 / 9 |
| Three clusters, nonspecific | Nonstroke; Recorded | 870/1,316 (66.1) | 55/636 (8.6) | 56.70 (53.21–60.19) | 10 / 10 |
| Three clusters, nonspecific | Nonstroke; Timing-confirmed | 862/1,316 (65.5) | 54/636 (8.5) | 56.23 (52.74–59.72) | 10 / 10 |
| *Within agency–receiving-hospital comparisons* | | | | | |
| All screen-positive | Stroke; Recorded | 1,981/2,691 (73.6) | 14/95 (14.7) | 61.80 (53.45–70.16) | 31 / 17 |
| All screen-positive | Nonstroke; Recorded | 2,961/4,278 (69.2) | 75/765 (9.8) | 58.17 (55.41–60.94) | 37 / 24 |

All rows use screen-positive encounters. Agency-adjusted differences are impression-positive minus impression-negative estimates from separate stroke/nonstroke linear probability models with agency fixed effects and HC3 intervals; counts give observed systems or pairs / systems or pairs with both impression groups. Pair-adjusted estimates replace agency effects with agency $\times$ standardized receiving-hospital effects (EDISPOSITION_01), retain blank destinations as a category, and use all 2,786 strokes and 5,043 nonstrokes. No destinations were blank. Three stroke and four nonstroke singleton pairs were retained but contributed no within-pair information to the impression coefficient. Among 16 pairs with at least 30 screen-positive, impression-positive encounters, notification rates ranged from 35.3% to 100.0% (quartiles, 57.5%, 64.8%, 74.7%). In the six pairs with rates $\geq$70%, notification occurred in 1,139/1,326 strokes with impression (85.9%) versus 9/55 without (16.4%), and in 1,655/2,008 nonstrokes with impression (82.4%) versus 43/336 without (12.8%). Pair eligibility and rates pooled both outcomes; subgroup rates are crude descriptions. Recorded notification requires any eDisposition.24 value of Yes-Stroke. Timing-confirmed alerts occurred more than 0 and at most 120 minutes before arrival. The three-cluster definition excludes focal weakness and numbness. Missing alerts may reflect undocumented radio/phone communication or differing formal-alert processes. These associations are not causal effects.

**Table S15.** Timing of stroke screening relative to prenotification and transfer of care (continued)

| System | Eligible screened No. | Both times, No. (%) | Screen strictly before, No. (%) | Equal / after, No. | All-pair interval, median [IQR], min |
| --- | ---: | ---: | ---: | ---: | ---: |
| *Notification* | | | | | |
| All systems | 5,970 | 4,246 (71.1) | 3,864 (91.0) | 122 / 260 | 10.1 [5.0, 16.0] |
| Agency A | 616 | 555 (90.1) | 483 (87.0) | 33 / 39 | 9.0 [3.0, 14.6] |
| Agency B | 207 | 186 (89.9) | 178 (95.7) | 5 / 3 | 14.9 [9.9, 19.9] |
| Agency C | 171 | 149 (87.1) | 137 (91.9) | 3 / 9 | 10.2 [5.8, 14.0] |
| Agency D | 944 | 873 (92.5) | 817 (93.6) | 20 / 36 | 9.1 [5.0, 14.1] |
| Agency E | 1,088 | 854 (78.5) | 741 (86.8) | 36 / 77 | 11.8 [4.0, 18.2] |
| Agency F | 275 | 220 (80.0) | 200 (90.9) | 0 / 20 | 10.0 [5.0, 14.2] |
| Agency G | 244 | 242 (99.2) | 236 (97.5) | 3 / 3 | 15.8 [10.0, 22.0] |
| Agency H | 27 | 24 (88.9) | 23 (95.8) | 0 / 1 | 13.5 [8.0, 17.2] |
| Agency I | 369 | 66 (17.9) | 58 (87.9) | 3 / 5 | 11.5 [2.8, 17.6] |
| Agency J | 2,029 | 1,077 (53.1) | 991 (92.0) | 19 / 67 | 10.0 [5.0, 15.0] |
| *Transfer of care* | | | | | |
| All systems | 20,313 | 7,738 (38.1) | 7,713 (99.7) | 1 / 24 | 39.9 [30.0, 50.0] |
| Agency A | 993 | 853 (85.9) | 851 (99.8) | 1 / 1 | 34.0 [25.0, 44.5] |
| Agency B | 342 | 290 (84.8) | 290 (100.0) | 0 / 0 | 36.0 [29.1, 45.0] |
| Agency C | 805 | 613 (76.1) | 596 (97.2) | 0 / 17 | 40.8 [30.9, 52.6] |
| Agency D | 3,746 | 781 (20.8) | 781 (100.0) | 0 / 0 | 36.0 [27.7, 46.5] |
| Agency E | 1,910 | 1,522 (79.7) | 1,522 (100.0) | 0 / 0 | 43.0 [34.0, 53.2] |
| Agency F | 912 | 692 (75.9) | 686 (99.1) | 0 / 6 | 43.9 [34.3, 53.2] |
| Agency G | 913 | 839 (91.9) | 839 (100.0) | 0 / 0 | 39.0 [30.0, 50.0] |
| Agency H | 136 | 0 (0.0) | — | 0 / 0 | — |
| Agency I | 1,144 | 137 (12.0) | 137 (100.0) | 0 / 0 | 34.0 [25.0, 44.9] |
| Agency J | 9,412 | 2,011 (21.4) | 2,011 (100.0) | 0 / 0 | 40.0 [30.0, 51.0] |

All encounters meet the primary documented-screen-result criterion; notification comparisons also require recorded stroke notification. Analyses use the earliest valid screen and notification timestamps; source timing rows may record a result or scale type. Both-time coverage uses all eligible encounters as the denominator; the before percentage uses pairs with both times. Intervals are target time minus screen time across all timed pairs, including zero and negative intervals. Among strictly preceding notification pairs, the median was 11.0 min (IQR, 6.7–16.8). Missing pairs are not assumed to precede the target. Recorded timestamps do not establish when clinicians reviewed the results.

**Table S16.** A. Targeted review of discordant screens and the share of additions beyond impression

| | Discordant screens by outcome | | | Overall strategy performance | | |
|---|---|---|---|---|---|---|
| Strategy | Outcome | Added flags, No. (95% CI) | Share flagged, % (95% CI) | Nonstroke flags per added stroke (95% CI) | Sensitivity, % (95% CI) | Specificity, % (95% CI) |
| *Cross-validation ($n = 20{,}313$). Discordant screens included 95 strokes and 765 nonstrokes.* | | | | | | |
| Impression alone | Stroke | 0 (0–0) | 0.0 (0.0–0.0) | — | 88.29 (87.17–89.33) | 64.44 (63.73–65.18) |
| | Nonstroke | 0 (0–0) | 0.0 (0.0–0.0) | | | |
| Accept all discordant screens | Stroke | 95 (76–114) | 100.0 (100.0–100.0) | 8.05 (6.61–10.18) | 90.98 (90.00–91.94) | 59.88 (59.17–60.64) |
| | Nonstroke | 765 (714–817) | 100.0 (100.0–100.0) | | | |
| Four-label rule | Stroke | 75 (59–93) | 78.9 (70.5–86.7) | 6.44 (5.12–8.40) | 90.42 (89.41–91.36) | 61.56 (60.83–62.31) |
| | Nonstroke | 483 (439–526) | 63.1 (59.7–66.4) | | | |
| Structured model | Stroke | 82 (64–100) | 86.3 (79.7–92.9) | 4.66 (3.76–6.05) | 90.62 (89.64–91.60) | 62.16 (61.45–62.92) |
| | Nonstroke | 382 (345–420) | 49.9 (46.3–53.5) | | | |
| Augmented model | Stroke | 35 (24–47) | 36.8 (27.2–46.9) | 2.63 (1.82–4.00) | 89.28 (88.20–90.26) | 63.89 (63.18–64.63) |
| | Nonstroke | 92 (74–111) | 12.0 (9.8–14.4) | | | |
| *Temporal validation ($n = 10{,}335$). Discordant screens included 49 strokes and 417 nonstrokes.* | | | | | | |
| Impression alone | Stroke | 0 (0–0) | 0.0 (0.0–0.0) | — | 88.49 (87.01–90.05) | 65.43 (64.40–66.39) |
| | Nonstroke | 0 (0–0) | 0.0 (0.0–0.0) | | | |
| Accept all discordant screens | Stroke | 49 (36–63) | 100.0 (100.0–100.0) | 8.51 (6.43–11.86) | 91.36 (90.02–92.66) | 60.59 (59.56–61.60) |
| | Nonstroke | 417 (377–457) | 100.0 (100.0–100.0) | | | |
| Four-label rule | Stroke | 37 (25–49) | 75.5 (62.0–87.2) | 7.14 (5.22–10.68) | 90.65 (89.29–92.01) | 62.37 (61.33–63.38) |
| | Nonstroke | 264 (232–296) | 63.3 (58.7–67.9) | | | |
| Structured model | Stroke | 40 (28–53) | 81.6 (70.4–92.1) | 5.18 (3.79–7.49) | 90.83 (89.46–92.18) | 63.03 (62.01–64.04) |
| | Nonstroke | 207 (179–235) | 49.6 (44.7–54.3) | | | |
| Augmented model | Stroke | 21 (13–31) | 42.9 (29.2–57.6) | 2.43 (1.46–4.23) | 89.72 (88.26–91.14) | 64.84 (63.80–65.81) |
| | Nonstroke | 51 (37–65) | 12.2 (9.1–15.4) | | | |

*Share of all additional model flags beyond impression arising from discordant screens*

| Model | Outcome | Targeted additions | All additions | Share, % (95% CI) |
|---|---|---|---|---|
| *Cross-validation* | | | | |
| Structured | Stroke | 82 | 119 | 68.91 (60.17–76.75) |
| Structured | Nonstroke | 382 | 675 | 56.59 (53.00–60.13) |
| Structured | All | 464 | 794 | 58.44 (55.03–61.72) |
| Augmented | Stroke | 35 | 39 | 89.74 (78.94–97.78) |
| Augmented | Nonstroke | 92 | 123 | 74.80 (66.96–82.73) |
| Augmented | All | 127 | 162 | 78.40 (71.97–85.09) |
| *Temporal validation* | | | | |
| Structured | Stroke | 40 | 56 | 71.43 (59.26–83.05) |
| Structured | Nonstroke | 207 | 396 | 52.27 (47.35–57.14) |
| Structured | All | 247 | 452 | 54.65 (50.11–59.16) |
| Augmented | Stroke | 21 | 25 | 84.00 (68.42–96.30) |
| Augmented | Nonstroke | 51 | 85 | 60.00 (49.33–69.77) |
| Augmented | All | 72 | 110 | 65.45 (56.19–74.11) |

All strategies retain every positive stroke impression. They add flags only among positive screens without a stroke impression. Models use the training-selected thresholds in main Table 4 without subgroup recalibration. Additional Methods 6 defines the four-label rule. Overall sensitivity and specificity use the entire evaluation cohort. A dash indicates an undefined ratio. The 0% and 100% shares are fixed by design.

For each outcome, we divided the number of added flags by the number of discordant encounters. In the lower section, we divided model flags among discordant screens by all model flags without a stroke impression. We recalculated numerators and denominators in each of 2,000 paired bootstrap samples of encounters, within outer folds for cross-validation and without stratification for temporal validation. Decisions were fixed. The 2.5th and 97.5th percentiles give the 95% CIs.

**Table S16.** B. Paired comparisons of review strategies

| Contrast | Added-stroke difference (95% CI) | Added-nonstroke difference (95% CI) | Sensitivity difference, pp (95% CI) | Specificity difference, pp (95% CI) |
|---|---:|---:|---:|---:|
| *Cross-validation* | | | | |
| Structured minus four-label rule | 7 (−2 to 17) | −101 (−138 to −64) | 0.20 (−0.06 to 0.48) | 0.60 (0.38–0.82) |
| Augmented minus four-label rule | −40 (−55 to −26) | −391 (−433 to −351) | −1.13 (−1.55 to −0.74) | 2.33 (2.09–2.58) |
| Augmented minus structured | −47 (−61 to −34) | −290 (−323 to −258) | −1.33 (−1.74 to −0.97) | 1.73 (1.54–1.93) |
| *Temporal validation* | | | | |
| Structured minus four-label rule | 3 (−5 to 11) | −57 (−85 to −30) | 0.18 (−0.29 to 0.64) | 0.66 (0.35–0.99) |
| Augmented minus four-label rule | −16 (−26 to −6) | −213 (−242 to −182) | −0.93 (−1.51 to −0.35) | 2.47 (2.12–2.81) |
| Augmented minus structured | −19 (−28 to −11) | −156 (−180 to −132) | −1.11 (−1.65 to −0.65) | 1.81 (1.53–2.09) |

Each difference equals the first strategy minus the second. Positive sensitivity or specificity differences favor the first strategy. Differences in counts indicate how many additional strokes and nonstrokes each strategy flagged. Confidence intervals come from paired bootstrap comparisons of the decisions in Panel A. Values for sensitivity and specificity are in percentage points (pp).

**Table S17.** A. Field rules and review of encounters flagged by neither screen nor impression

| Policy | TP | FP | TN | FN | Specificity, % | Sensitivity, % |
| --- | ---: | ---: | ---: | ---: | ---: | ---: |
| Screen AND impression | 2,691 | 4,278 | 12,508 | 836 | 74.51 | 76.30 |
| Screen | 2,786 | 5,043 | 11,743 | 741 | 69.96 | 78.99 |
| Impression | 3,114 | 5,969 | 10,817 | 413 | 64.44 | 88.29 |
| Screen OR impression | 3,209 | 6,734 | 10,052 | 318 | 59.88 | 90.98 |
| Training-selected model | 3,001 | 5,091 | 11,695 | 526 | 69.67 | 85.09 |
| Review of encounters flagged by neither, training-selected thresholds | 3,246 | 7,027 | 9,759 | 281 | 58.14 | 92.03 |
| Screen OR impression OR protocol | 3,231 | 6,979 | 9,807 | 296 | 58.42 | 91.61 |
| Protocol-inclusive review | 3,265 | 7,237 | 9,549 | 262 | 56.89 | 92.57 |

Model decisions use fold-specific thresholds under the 30% development false-positive-rate cap. The three-way union preserves screen and impression positives, adding 37 strokes and 293 nonstroke flags and leaving 281 strokes unflagged. It retains 93 screen-positive strokes missed by the standalone model: 80 impression-positive and 13 impression-negative. At a separate deterministic threshold matching screening specificity, the model adds 303 stroke detections and loses 95 screening detections; these are different policies. The protocol-inclusive baseline flags 3,231 strokes and 6,979 nonstrokes. Unchanged model decisions add 34 strokes and 258 nonstrokes, leaving 262 strokes unflagged. Sensitivity increases 0.96 points (95% CI, 0.66 to 1.30), specificity decreases 1.54 points (1.34 to 1.72), and nonstroke flags per added detection are 7.59 (5.41 to 11.17).

**Table S17.** B. Review of encounters flagged by neither rule at illustrative conditional FPR targets

| Conditional FPR target | Specificity, % (95% CI) | Sensitivity, % (95% CI) | Extra strokes / 1,000 (95% CI) | Extra nonstrokes / 1,000 (95% CI) | Nonstroke flags / detection (95% CI) |
| --- | ---: | ---: | ---: | ---: | ---: |
| 5% | 59.25 (58.53 to 59.96) | 91.41 (90.48 to 92.38) | 0.74 (0.34 to 1.18) | 5.27 (4.38 to 6.30) | 7.13 (4.50 to 15.71) |
| 10% | 57.45 (56.82 to 58.12) | 92.57 (91.69 to 93.48) | 2.76 (1.92 to 3.50) | 20.13 (18.21 to 21.86) | 7.30 (5.66 to 10.21) |
| 15% | 55.02 (54.42 to 55.66) | 93.54 (92.70 to 94.39) | 4.43 (3.50 to 5.37) | 40.17 (37.76 to 42.34) | 9.07 (7.40 to 11.36) |
| 20% | 52.34 (51.78 to 52.95) | 94.47 (93.71 to 95.24) | 6.06 (5.02 to 7.14) | 62.32 (59.47 to 64.98) | 10.29 (8.64 to 12.39) |
| 30% | 46.50 (46.01 to 47.02) | 96.00 (95.34 to 96.63) | 8.71 (7.43 to 9.94) | 110.57 (107.22 to 113.82) | 12.69 (11.03 to 14.88) |
| 40% | 40.25 (39.82 to 40.70) | 96.88 (96.33 to 97.47) | 10.24 (8.91 to 11.67) | 162.21 (158.67 to 165.81) | 15.84 (13.85 to 18.23) |

Scores use the 86-predictor structured model. Intervals use 2,000 paired samples with threshold reselection. Budgets apply to 11,743 screen-unflagged nonstrokes, including impression positives; additions are relative to screen OR impression. Per-1,000 quantities use all 20,313 encounters. The six targets added 15, 56, 90, 123, 177, and 208 strokes and 107, 409, 816, 1,266, 2,246, and 3,295 nonstroke flags, respectively. FPR, false-positive rate.

**Table S18.** Structured XGBoost probability performance before and after class-weight correction

| Probability scale | AUROC | AUPRC | Brier | Intercept | Slope |
| --- | ---: | ---: | ---: | ---: | ---: |
| *Encounter cross-validation* | | | | | |
| Raw weighted | 0.8492 | 0.5490 | 0.1553 | −1.4873 | 1.0323 |
| Weight-offset corrected | 0.8492 | 0.5490 | 0.1056 | 0.1231 | 1.0323 |
| *Agency-held-out evaluation* | | | | | |
| Raw weighted | 0.8301 | 0.5198 | 0.1608 | −1.4692 | 1.0430 |
| Weight-offset corrected | 0.8297 | 0.5234 | 0.1092 | 0.1123 | 1.0657 |

Corrected probability is $p/[w(1-p)+p]$, where $w$ is the model's training negative/positive ratio. Transforming thresholds likewise preserves classifications and within-model ranks; differing fold/agency offsets can alter pooled ranks. Calibration intercept and slope are jointly estimated. Corrected metrics are point estimates without confidence intervals. The constant-prevalence Brier reference is 0.1435. Figure S1 shows calibration.

### Supplemental Figure

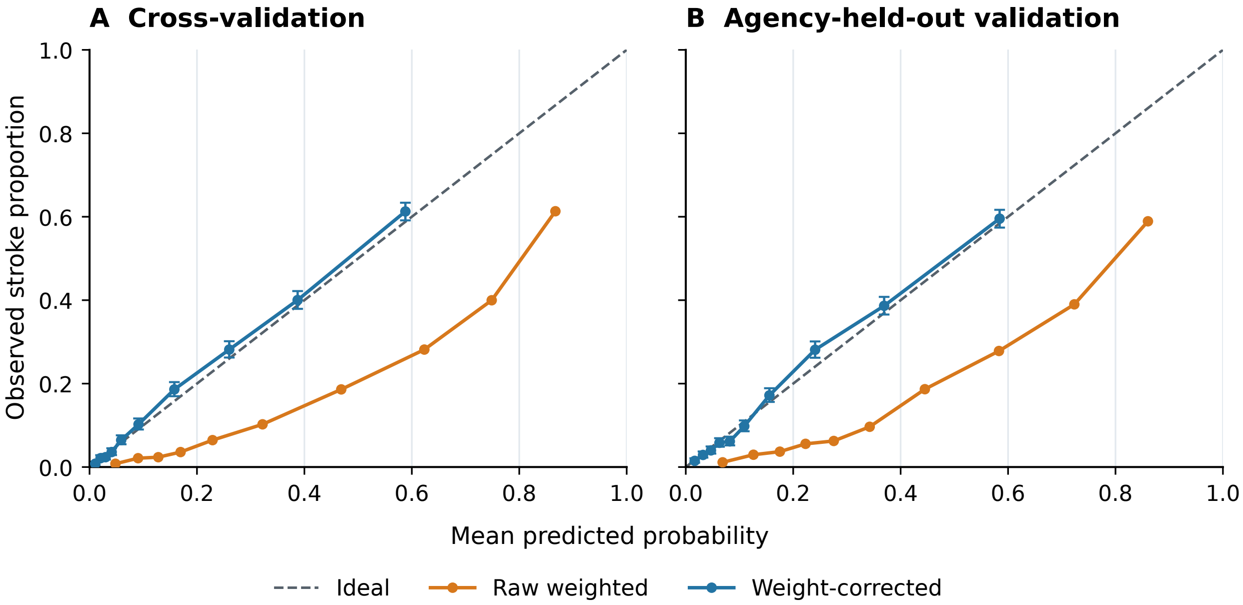



**Figure S1.** Structured XGBoost calibration in (A) cross-validation and (B) agency-held-out validation. Points summarize empirical bins of raw weighted and weight-corrected probabilities. Error bars are 95% Wilson intervals for corrected-score event proportions; dashed diagonals show ideal calibration. Bin assignments may differ by probability scale. Correction uses training class ratios without fitting held-out outcomes. Transforming saved thresholds with scores preserved classifications.
